# Causal relationships between weather variables can hinder model-based inference of their effects on disease transmission

**DOI:** 10.64898/2026.12.14.26370434

**Authors:** Cana Kussmaul, Franziska Frederking, Pietro Gemo, Laura Andrea Barrero-Guevara, Matthieu Domenech de Cellès

## Abstract

Quantifying the effects of weather on disease transmission is a key step in predicting and intervening on the impact of climate change on the burden of infectious diseases. While transmission models are a promising tool for this purpose, since they account for the non-linear dynamics inherent to infectious diseases, the causal relationships between weather variables are usually not considered. We hypothesize that this oversight limits our ability to obtain accurate estimates for the effect of weather on disease transmission. To investigate this, we simulate case-count data for respiratory viruses across diverse climates. Subsequently, we backfit transmission models to these synthetic data while varying the set of weather variables, and thereby the implicit assumptions, included in the estimation model. We show that the causal relationships among weather variables can introduce systematic biases in the estimated effects of weather and compromise the identifiability of the true causal drivers. Specifically, we highlight an issue of observational equivalence arising from the close connections between temperature, dew point temperature, and relative humidity. We posit that knowledge of these relationships is necessary to better specify and interpret transmission models and thereby illustrate the potential of integrating explicit causal frameworks when modeling weather-infectious disease relationships.

## Introduction

Climate change is expected to greatly affect human health, including through its impact on the emergence and incidence of infectious diseases^1,2^. Predicting and, where possible, intervening on this longer-term impact requires an understanding of the shorter-term effect of weather on disease transmission^3^. However, while weather has been hypothesized to be a driver for many respiratory pathogens, the specific variables and mechanisms constituting this effect are yet to be conclusively determined, even for extensively researched pathogens^4,5^. Influenza, for instance, has been linked to a range of environmental factors in both experimental and observational research^6–9^, with a still contentious debate focusing on whether temperature (Te) and relative humidity (RH) or absolute measures of humidity, such as dew point temperature (Td) alone, best explain the observed seasonal patterns^10–14^.

While experimental studies can provide robust causal evidence on potential mechanisms through which weather variables may affect the pathogen and host, there is a need for observational studies to examine these relationships at a population level^15,16^. Attributing changes in observed incidence to the weather, however, is complicated by a number of factors, including the non-linear dynamics produced by endogenous drivers of transmission. Transmission models directly address this challenge by allowing for the explicit modeling of transmission mechanisms, making them a particularly promising tool for causal inference, compared to less mechanistic, statistical methods^17,18^. Nonetheless, mechanistic models are not immune to bias as they, by definition, assume a causal structure. Hence, they produce unbiased estimates only if this assumed structure is sufficiently close to that of the true data-generating process^19,20^. While attributing importance to the causal structure of the transmission model itself is inherent to this methodological approach, there is less recognition of the need to consider how highly interconnected covariates, such as weather variables^21^, fit into this structure.

To explore the impact of not taking the causal relationships between Te, Td, and RH into account, we first propose the diagram depicted in Figure S1 to describe these causal links. RH can be roughly defined as the ratio of the water vapor in the air to the maximum amount of water vapor the air can contain at a given Te and pressure. While Td, an absolute measure of humidity, has a positive effect on RH, Te has a negative effect, since the maximum moisture content of air (i.e., the denominator for RH) increases with increasing Te. This relationship is well established and consistent to the extent that it is possible to calculate the value of any of the three variables based on the value of the other two alone^22^. A simple, linear approximation

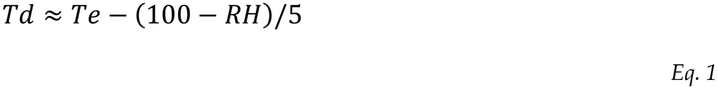

holds in humid conditions (RH>50%)^23^. A less formalized relationship can also be observed between Te and Td, which are often highly correlated. Since the saturation vapor pressure of water increases with increasing Te, colder air often contains less moisture than warm air, even when not approaching saturation^24^. This is represented as a direct positive effect of Te on Td in Figure S1. We also added a tentative shared ancestor for Te and Td since, in some cases, they are affected by the same atmospheric processes^24,25^.

Given the interconnectedness of this causal structure, the principal aim of this study is to illustrate how the relationships between weather variables may affect model-based inference for their effects on disease transmission. Leveraging simulated data, we systematically test how implicit assumptions in the weather component of transmission models affect estimates. We show that the causal structure inherent to weather variables frequently results in biased estimates and can lead to indistinguishability between competing hypotheses.

## Methods

The workflow for this simulation study is summarized in Figure 1. We first specified a transmission model, allowing weather data from four distinct climates to modulate the transmission rate. Using this model, we simulated case-count data under two scenarios differing in the set of weather variables influencing transmission. To test the impact of the assumptions implicit in the weather component, we then backfitted three model versions, each estimating the effects of a different set of weather variables, to every simulated dataset. Finally, we compared estimates to their known true value and inspected the relative performance of the model versions using the Akaike Information Criterion^26^ (AIC).

**Figure 1.**
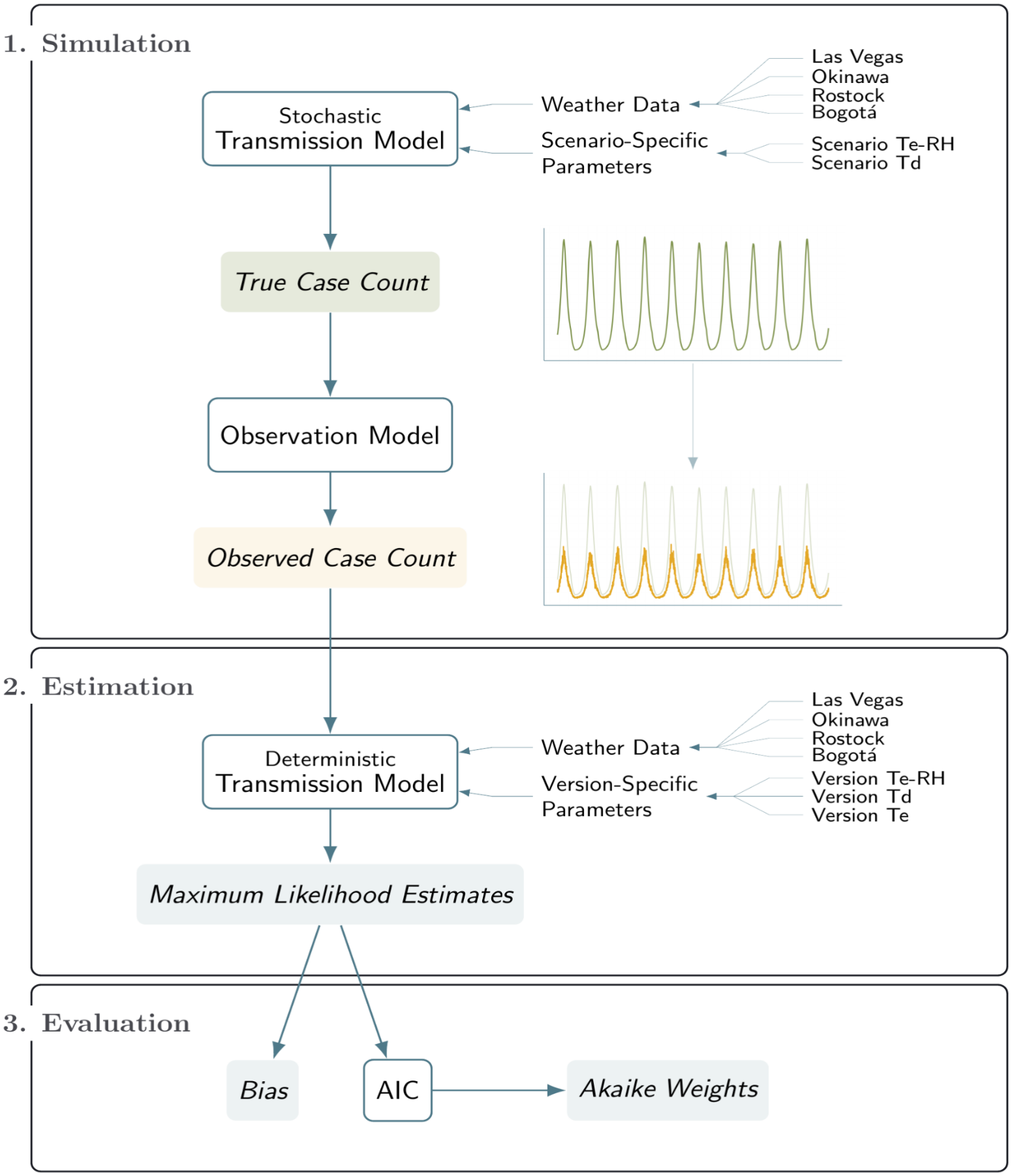
Schematic illustrating the workflow for this study. The transmission model for simulation differs from that used for estimation in that process noise is included for simulation but not accounted for during estimation. Model outputs are shaded in color. The plots illustrating the true and observed case-count are based on the simulated time series for Okinawa (Scenario Td, stochastic repetition 1), the y-axes are square-root transformed for illustrative purposes. Abbreviations/Acronyms: Temperature (Te), Relative Humidity (RH), Dew Point Temperature (Td).

### Weather data

To represent a variety of different climates, we chose the following cities (and their corresponding Köppen–Geiger climate classifications^27^) as example locations: Bogotá (*Cfb,* subtropical highland climate), Las Vegas (*BWh,* hot desert climate), Rostock (*Cfb*, oceanic climate), and Okinawa (*Cfa*, humid subtropical climate). Daily weather data for the approximate city center of each of these locations were obtained through the R package *nasapower*^28^ from the National Aeronautics and Space Administration (NASA) Langley Research Center’s Prediction Of Worldwide Energy Resources (POWER) project. Variables extracted included temperature at 2 meters (Te), dew/frost point at 2 meters (Td), and relative humidity at 2 meters (RH). For each location and variable, we used 10 years of data (January 2014–December 2023).

### Transmission Model

We simulated case-count data from a discrete-time SE2I2RS model (see supplementary materials, section 1.1) parameterized to resemble the transmission dynamics of a hypothetical seasonal respiratory virus with annual peaks in incidence (see Table S1 for parameter values).

### Transmission Rate

To represent seasonal factors other than weather affecting the transmission rate, we included a period of reduced transmission during the Northern Hemisphere summer, as a proxy for school holidays (see supplementary materials, section 1.1.1). Weather variables were included to modify the transmission rate *β_t_* exponentially via parameters *δ_Te_* (effect of Te), *δ_Td_* (effect of Td), and *δ_RH_* (effect of RH).

The overall transmission rate (*β_t_*) is given by the product of the mean transmission rate (*β̅*), the effect of weather, the effect of “school holidays” (*H_t_*), and additional process noise (*dW_t_*):

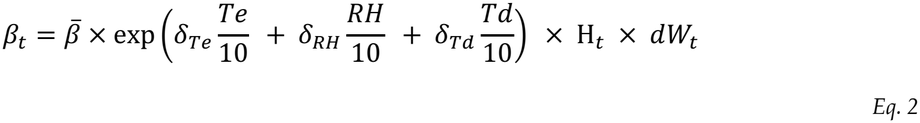

where *Te* and *Td* are in °C, and *RH* is in %, each centered on their location-specific mean. We divided weather variables by 10 in order to avoid exceedingly small coefficients for their effect.

### Simulation

For every climate, we simulated two scenarios (Τable 1), corresponding to competing hypotheses regarding the set of weather variables driving influenza transmission. In simulation scenario Te-RH, Te and RH each have a negative effect on the transmission rate while Td does not have any simulated effect. Scenario Td was simulated so that Td alone has a negative effect on transmission. In order to simulate the noise and underreporting typically found in case-count data, we specified a negative binomial observation model (see supplementary materials, section 1.1.2). To ensure results are not contingent on any specific realization of the stochastic processes in the process and observation model, each simulation was repeated 100 times.

### Estimation

Diverging from the otherwise identical simulation model, we assumed a fully deterministic process model for the estimation model. We also fitted three different versions of the model to every set of simulated data, differing in the set of weather variables they included (Table 1). Model version Te-RH matched simulation scenario Te-RH, in that *δ_Te_*and *δ_RH_* were estimated while Td was not included in the model and thereby implicitly assumed not to have a relevant effect. Correspondingly, model version Td matched simulation scenario Td in that *δ_Td_* alone was estimated. Finally, model version Te differed from both simulation scenarios by estimating only *δ_Te_*, implicitly assuming no effect of RH or Td. In addition to the weather parameters, each model estimated the mean reporting rate *ρ̅*, the overdispersion parameter *ρ_k_* and the basic reproduction number R_0_. All other parameters were fixed at their true value. Each model was fitted to the simulated data using trajectory matching to obtain maximum-likelihood estimates, employing the subplex optimization algorithm^29^ (see supplementary materials, sections 1.2 & 1.4).

**Table 1.** Weather variables included in the model for simulation (column 1) and estimation (column 2). The remaining weather variable(s) in each scenario and model version were assumed to have no direct effect (i.e., the parameter value for their effect was fixed at 0). Column 3 gives a unique identifier for each combination of simulation scenario and estimation model version.

| **Simulation Scenario** | **Estimation Model version** | **Fitting Scenario** |
|---|---|---|
| **1.** Temperature and Relative Humidity (Te-RH) | **1.** Temperature and Relative Humidity (Te-RH) | Te-RH/Te-RH (control) |
|  | **2.** Dew Point (Td) | Te-RH/Td |
|  | **3.** Temperature (Te) | Te-RH/Te |
| **2.** Dew point (Td) | **1.** Temperature and Relative Humidity (Te-RH) | Td/Te-RH |
|  | **2.** Dew Point (Td) | Td/Td (control) |
|  | **3.** Temperature (Te) | Td/Te |

### Model evaluation and comparison

We defined the true parameter values of the simulation model as the estimands for this study. For the weather variables, this means that the estimand is their direct effect, i.e., unless we actively simulated an effect of a weather variable, the estimand will be 0, even if that weather variable indirectly affects transmission through its effect on other weather variables. We calculated the bias, i.e., the difference between true and estimated parameter values (e.g., *δ̂_Te_* − *δ_Te_*, where the estimated parameter value is indicated by the hat), for each estimate and report its mean (MB) and the mean standard error (MSE) across within-scenario stochastic replicates for each parameter.

Lastly, we computed the AIC^26^ for each model fit and assessed the relative performance of different model versions on the same dataset using Akaike weights, which, for each model, represent the probability that this model is the best (i.e., has the smallest Kullback-Leibler distance^30^) given the data and the competing models^31^.

## Results

In general, when the estimation model matched the simulation scenario, estimates for the weather effects were accurate (absolute MB < 0.003) and fairly precise (MSE < 0.008) for all climates (Table 2). Conversely, whenever they did not match, estimates were biased. Different biasing mechanisms, outlined and illustrated below, lead to these results in the different scenarios. Non-weather parameters were estimated relatively accurately regardless of which model version was fitted to the simulations, although deviations were observable in non-matching fitting scenarios, particularly in the overdispersion parameter *ρ_k_* (Figure S2).

**Table 2.** Mean of the difference between the true and estimated parameter value (mean standard error) for the effect of weather variables by location and scenario. Abbreviations/Acronyms: Temperature (Te), Relative Humidity (RH), Dew Point Temperature (Td)

|  |  | **δ<sub>Te</sub>** |  |  |  | **δ<sub>Td</sub>** |  |  |  | **δ<sub>RH</sub>** |  |  |  |
| ***Simulation Scenario*** | ***Model Version*** | **Las Vegas** | **Bogotá** | **Rostock** | **Okinawa** | **Las Vegas** | **Bogotá** | **Rostock** | **Okinawa** | **Las Vegas** | **Bogotá** | **Rostock** | **Okinawa** |
|---|---|---|---|---|---|---|---|---|---|---|---|---|---|
| **Te-RH** | Te - RH | 0.000 (0.0007) | −0.003 (0.0078) | 0.000 (0.0009) | 0.000 (0.0014) | — |  |  |  | 0.000 (0.0005) | 0.000 (0.0013) | 0.000 (0.0012) | 0.000 (0.0013) |
|  | Td | — |  |  |  | −0.089 (0.0021) | −0.232 (0.0061) | −0.035 (0.0007) | −0.100 (0.0009) | — |  |  |  |
|  | Te | 0.082 (0.0008) | 0.167 (0.0087) | 0.031 (0.0006) | −0.052 (0.0012) | — |  |  |  | — |  |  |  |
| **Td** | Te - RH | −0.104 (0.0008) | −0.124 (0.0073) | −0.127 (0.0008) | −0.126 (0.0014) | — |  |  |  | −0.061 (0.0005) | −0.030 (0.0012) | −0.023 (0.0011) | −0.027 (0.0013) |
|  | Td | — |  |  |  | 0.000 (0.0009) | −0.002 (0.0052) | 0.000 (0.0007) | 0.000 (0.0008) | — |  |  |  |
|  | Te | −0.015 (0.0010) | −0.047 (0.0072) | −0.116 (0.0007) | −0.148 (0.0010) | — |  |  |  | — |  |  |  |

### Simulation Scenario Te-RH: Indirect Effects and Confounding

#### Fitting Scenario Te-RH/Te

In this simulation scenario, we simulated an effect of both Te (*δ_Te_* = −0.06) and RH (*δ_RH_* = −0.06). When we fitted model version Te, estimating *δ_Te_* alone, to these simulations, the resulting estimates were biased and varied by climate (Figure 2B, Table 2). For Rostock and Las Vegas, estimates were near-null, i.e., moderately positively biased with an MB of 0.03 (MSE = 0.0006) and 0.08 (MSE = 0.0008), respectively. For Bogotá, estimates were more substantially biased (MB = 0.17, MSE = 0.0087), leading to positive estimates for the effect of Te despite the simulated negative effect. Finally, estimates for Okinawa were negatively biased, with a MB of –0.05 (MSE = 0.0012).

**Figure 2.**
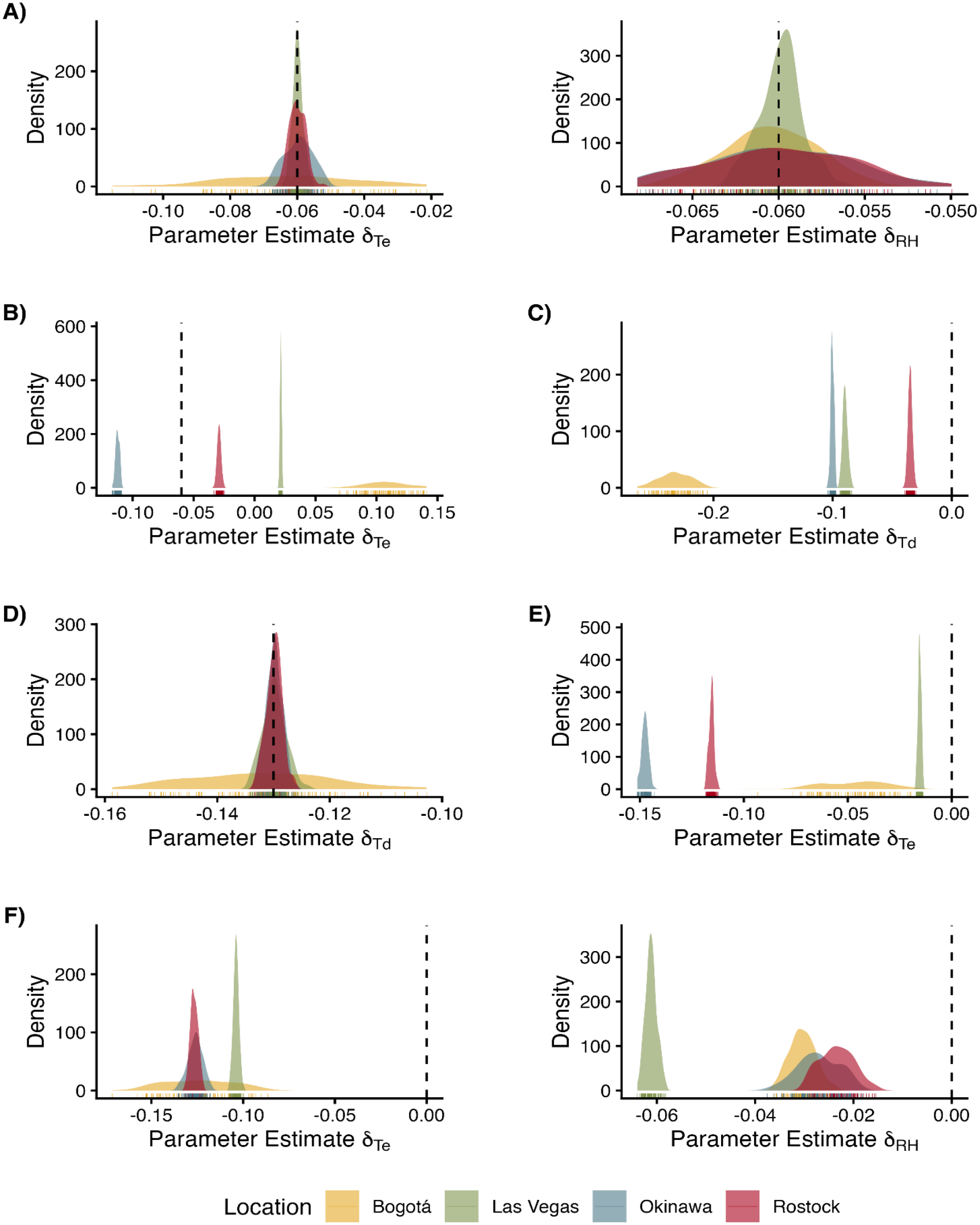
Density plot (across stochastic replicates) of Maximum Likelihood Estimates for the effect of weather variables. The true parameter values is indicated by the dashed line. A) Fitting Scenario Te-RH/Te-RH. B) Fitting Scenario Te-RH/Te. C) Fitting Scenario Te-RH/Td. D) Fitting Scenario Td/Td. E) Fitting Scenario Td/Te. F) Fitting Scenario Td/Te-RH. Abbreviations/Acronyms: Temperature (Te), Relative Humidity (RH), Dew Point Temperature (Td).

This pattern can be explained as a consequence of the causal structure illustrated in Figure 3 (Te-RH/Te) where four distinct paths lead from Te to the transmission rate: The direct causal path, two indirect causal paths (one via Td and RH and another just via RH) and the potential confounding path via the possible processes indicated by “?”. *δ̂_Te_* therefore corresponds to either the total (as opposed to direct) causal effect of Te or, if the confounding path is active, does not correspond to any true causal effect.

**Figure 3.**
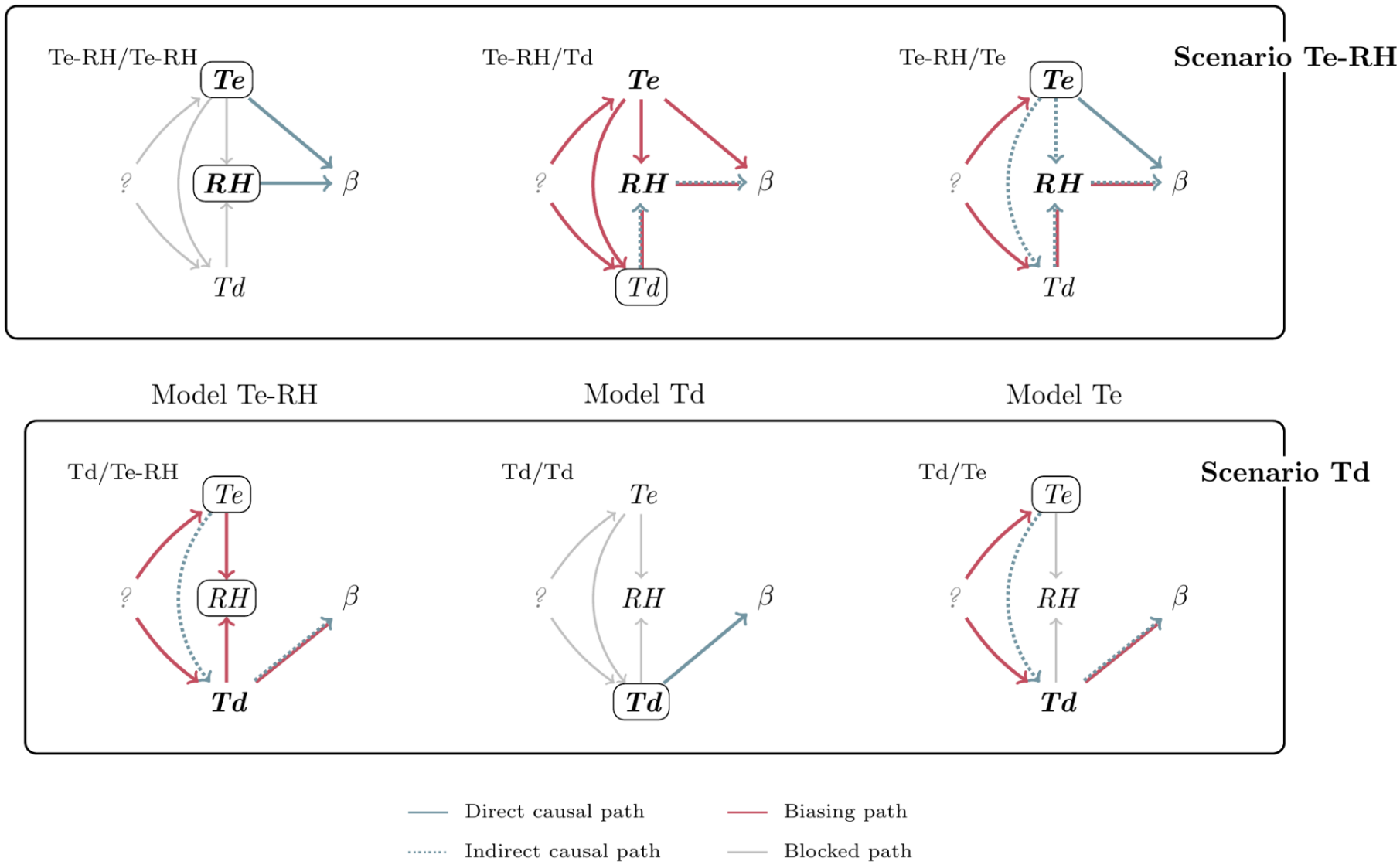
Schematic illustrating the causal and biasing paths for the effect of weather variables on the transmission rate β for each fitting scenario. Weather variables simulated to have a direct causal effect on the transmission rate are highlighted in bold; variables included in the estimation model are circled. The question mark illustrates the potential atmospheric processes influencing both Te and Td in some circumstances. The descriptions of paths as causal, biasing, or blocked always refer to the relationship to be estimated in each estimation scenario, i.e., that between the circled variable(s) and the transmission rate. Abbreviations/Acronyms: Temperature (Te), Relative Humidity (RH), Dew Point Temperature (Td).

Differences in estimates between climates are likely a result of differences in the relative importance of each causal path. For example, the indirect path via RH consists of two negative effects and is therefore positive overall (see vignette 4 in Barrero Guevara et al. ^15^). In Bogotá, neither Te nor Td exhibit much variation (Figure 4) compared to RH. As a result, this positive path dominates the total effect of Te, explaining the strongly positively biased estimate in this climate. Okinawa exhibits negatively biased estimates as a result of the stronger variation in Td compared to Te, which leads to a larger impact of the negative indirect path through Td.

**Figure 4.**
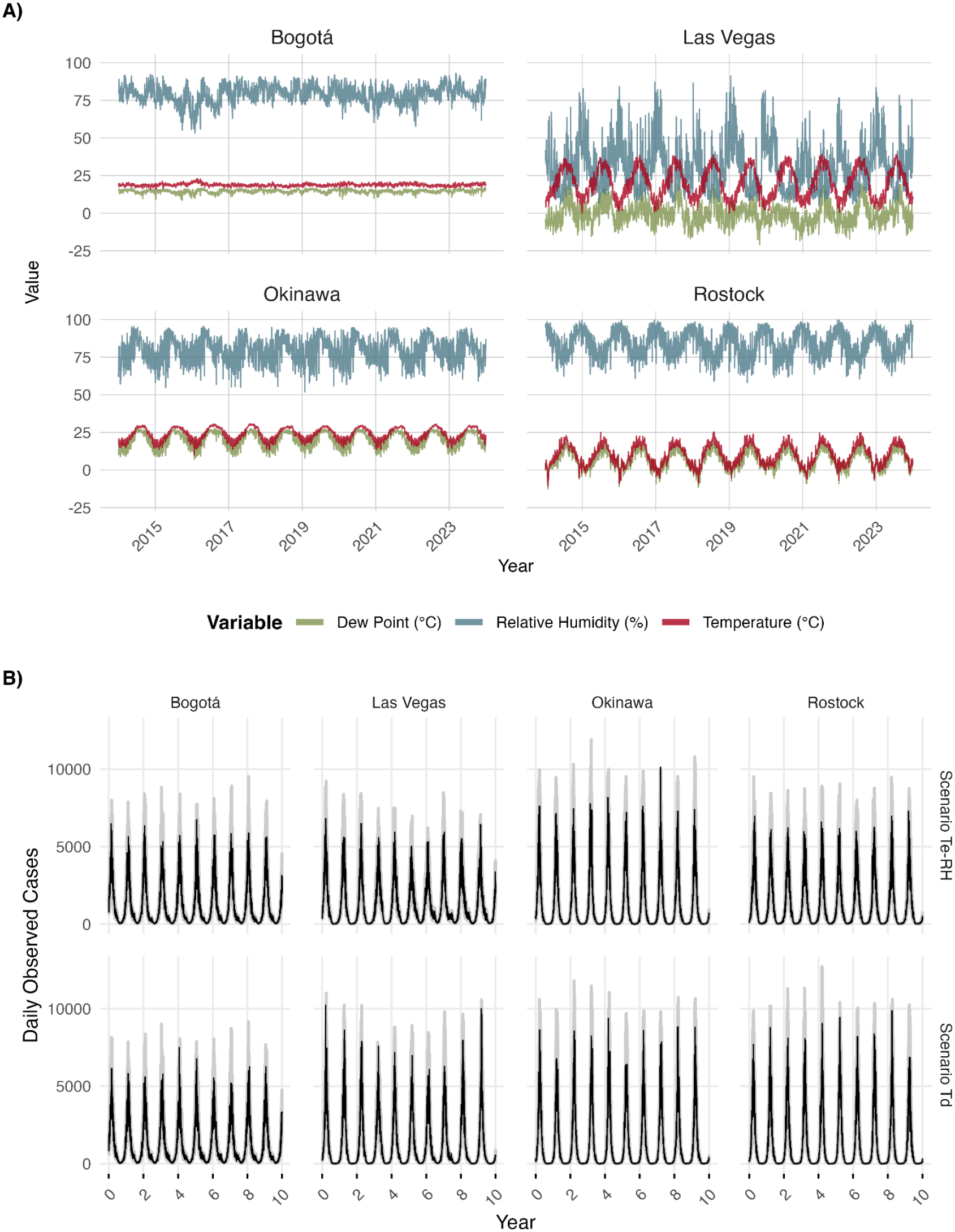
A) Real weather data (Dew Point Temperature, Temperature, and Relative Humidity) by location (2014 - 2023) B) Simulated case-count data by simulation scenario and location. For each combination of scenario and location one stochastic replicate is highlighted in black with the other 99 replicates in gray. Abbreviations/Acronyms: Temperature (Te), Relative Humidity (RH), Dew Point Temperature (Td).

#### Fitting Scenario Te-RH/Td

Estimates from model version Td were non-zero and negative across all locations despite δ_Td_ = 0. As with model version Te, the extent of bias in the estimates clearly differed by climate, with the MB ranging from −0.23 (MSE = 0.0061) in Bogotá to −0.04 (MSE = 0.0007) in Rostock. Here, in addition to the causal indirect path via RH, four non-causal paths via Te may affect the estimate (Figure 3, Te-RH/Td). Since all of these paths are negative (Figure S1), the estimates are exclusively negatively biased across the four climates.

#### Model Comparison

When comparing the performance of “true” model version Te-RH to versions Td and Te, the AIC reliably selected the true model.

Overall, results from simulation scenario Te-RH illustrate potential issues with fitting a model with a single explanatory weather variable to data that reflects the causal effect of more than one weather variable: The connections between weather variables give rise to confounding structures and non-generalizable indirect effects which may bias estimates of what is implicitly assumed to be a direct effect.

### Simulation Scenario Td: Collider Bias and Confounding

#### Fitting scenario Td/Te

In simulation scenario Td, transmission is only forced by Td. Estimates from model version Te did not reflect the absence of a direct effect. Instead, we observed non-zero estimates for every climate, with the MB ranging from –0.15 (MSE = 0.0010) in Okinawa to –0.02 (MSE = 0.0010) in Las Vegas. These biases are partly due to the indirect (but causal) effect of Te through Td, but may also be affected by the potential confounding path (Figure 3, Td/Te).

#### Fitting scenario Td/Te-RH

Model version Te-RH also produced non-zero estimates, despite the lack of a true direct causal effect for both variables. Here, with the important exception of Las Vegas (δ_Te_: MB = –0.10, SD = 0.001; δ_RH_: MB = –0.06, SD = 0.001), the biased estimates were remarkably consistent across climates (Figure 2F, Table 2). The MB for δ_RH_ only ranged from –0.02 (Rostock) to –0.03 (Bogotá & Okinawa), and that for δ_Te_ between –0.12 (Bogotá) and –0.13 (Rostock & Okinawa). Although other non-causal paths exist (Figure 3, Td/Te-RH), the dominant biasing mechanism in this scenario is that RH is determined by Te and Td. This not only means we condition on a collider in the Te-RH model, but also that, since Td can be linearly approximated from Te and RH (equation 1), the weather component of this model can effectively recreate the effect of Td through Te and RH. However, this approximation only holds in humid conditions (RH>50%)^23^, a threshold that is consistently exceeded in Rostock, Okinawa, and Bogotá, but not in the desert climate of Las Vegas. This is reflected in the estimates for δ_Te_ and δ_RH_, which very closely match the coefficients expected based on the linear approximation for the humid locations only (see supplementary materials, section 1.5).

#### Model Comparison

The AIC consistently identified the “true” model (version Td) as superior to version Te. However, version Te-RH outperformed the “true” model for a substantial proportion (40% in Bogotá, 57% in Rostock, and 74% in Okinawa) of the stochastic replicates (Figure 5). Las Vegas is the notable exception – here, the true model is reliably identified. We show that for Rostock, Okinawa, and Bogotá, we can almost perfectly reconstruct the true weather-forced multiplier to the transmission rate (forced by Td alone) based on the estimates *δ̂_Te_* and *δ̂_RH_* (Figure S3). This then leads to a model fit indistinguishable from that of the “true” model, both by visual inspection (Figure S4) and AIC.

**Figure 5.**
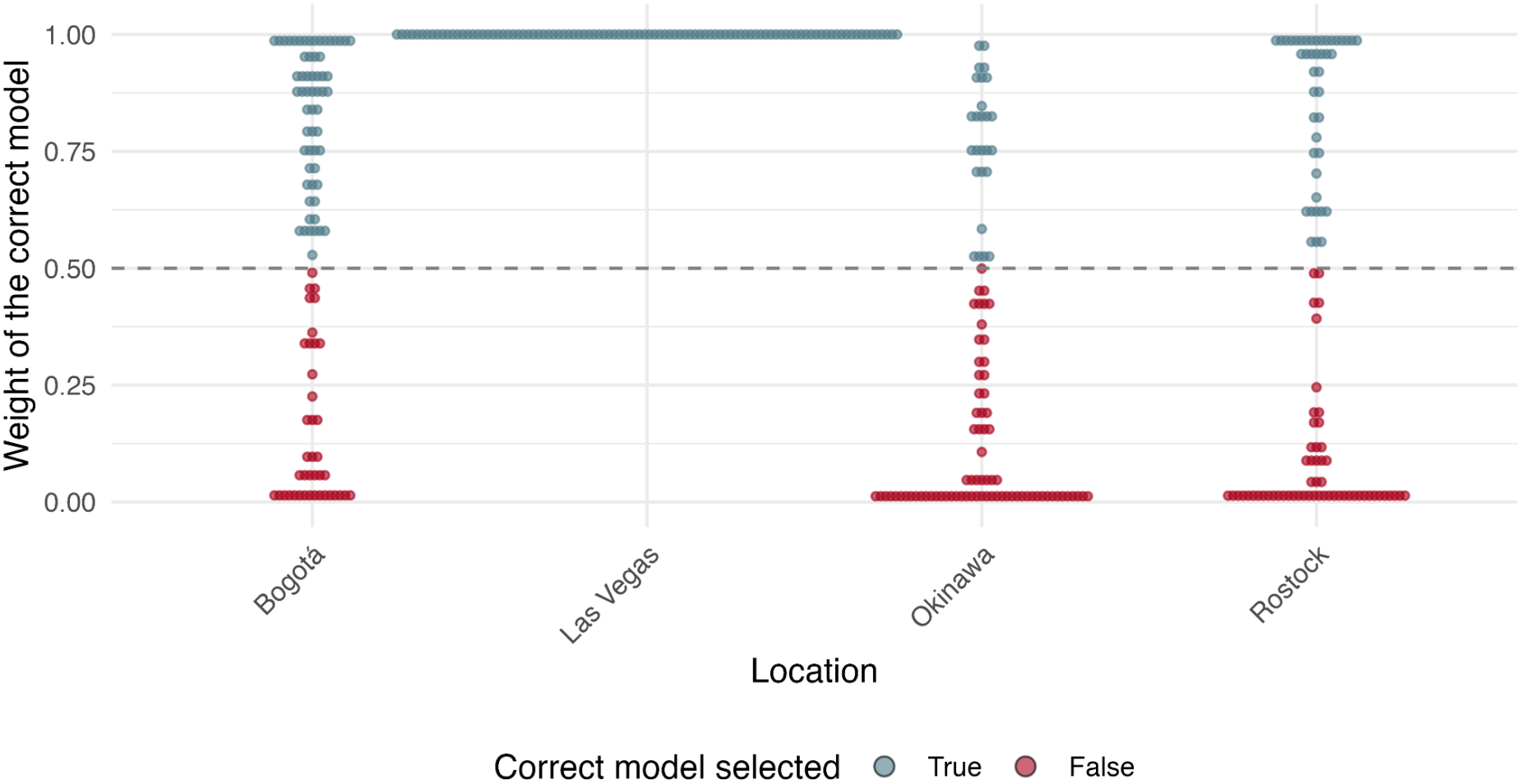
Akaike weights for the “correct” estimation model (Td) compared to the other estimation model versions (Te, Te-RH) by location. Each dot represents the weight calculated for a single replicate of simulation scenario Td. Although all three model versions were compared for each replicate, only two versions (Td and Te-RH) were ever assigned any weight, hence, a weight of 0.5 was chosen as the cut-off for model selection. Abbreviations/Acronyms: Temperature (Te), Relative Humidity (RH), Dew Point Temperature (Td).

### Sensitivity Analyses: Functional Form, R_0_, Noise, and Specific Humidity

In addition to the exponential form used in the main analysis, we tested two additional functional forms for the effect of meteorological variables on the transmission rate: linear and logistic (see supplementary materials, section 1.3). Tables S2 and S3 show that our results are robust to these changes. The patterns described above, including the distinguishability issue in fitting scenario Td/Te-RH (Figure S5), are preserved (see supplementary discussion section 2.1).

Further, we varied R_0_ (2.5 in all main analyses) to cover a broader range of hypothetical pathogens (R_0_ = 1.2, 5, and 10). While the proportion of misclassifications in fitting scenario Td/Te-RH was lower for the sensitivity analyses compared to R_0_ = 2.5 (ranging from 63% for Okinawa, R_0_ = 1.2 to 13% for Bogotá, R_0_ = 10), these still represent substantial proportions, i.e., the overall distinguishability problem remained robust to these changes (Figure S6). The climate-dependent patterns in the biases were preserved as well (Tables S4–S6).

Since we simulated our case-count data with minimal noise for the main analysis, we conducted sensitivity analyses at increased, more realistic^18,32,33^, levels of process and observation noise (Table S1). Increasing observation noise had little impact on results, except for a decrease in the precision of estimates (Table S7). Increasing process noise, on the other hand, had multiple consequences. While the patterns in the biases remained the same, estimates were much less consistent across stochastic replicates (Figure S7). This is in contrast to only slightly increased SEs (Table S8). In scenario Td/Te-RH, the AIC no longer always identified the correct model in Las Vegas: the incorrect model now had the higher Akaike weight in 31% of replicates (Figure S8). The proportion of misclassification, now 83%, 83%, and 91% for Bogotá, Rostock, and Okinawa respectively, also increased for the other locations.

Finally, while all absolute measures of humidity are closely related, they differ in their exact relationship to Te and RH ^24^. We therefore tested the impact of our chosen measure, Td, by replacing it with specific humidity (SH) in our simulation and estimation models (Tables S9 and S10). At the minimal noise levels of our main analysis, this change led to the distinguishability problem being almost fully eliminated for Rostock and Okinawa, with only 1% misclassification each, but not for Bogotá where the Te-RH model was selected in 39% of replicates (Figure S9). At the increased levels of process noise, however, the distinguishability issue was present again for all four locations (Figure S10) (see supplementary discussion section 2.2).

## Discussion

With our study, we aimed to 1) illustrate that estimates for the effect of weather on transmission are prone to bias even when accounting for the non-linearities and unobserved states inherent to infectious disease dynamics, and 2) explain how these biases arise due to causal links among weather variables. We simulated case-count data for a seasonal respiratory virus based on two scenarios and tested three model versions on each simulated dataset. We show that any mismatch between the weather variables included in the estimation versus the simulation model consistently biases estimates, but that these biases are predictable and therefore potentially avoidable through careful consideration of the underlying causal structure.

### The Importance of Defining an Estimand

For many pathogens, more than one weather variable has been suggested to have a causal effect on transmission^5,14,34–37^. Results from fitting scenario Te-RH/Te demonstrate that if more than one weather variable has a causal effect on transmission, but the fitted model implicitly assumes a single causal variable, the resulting estimate does not match the true direct effect of that variable since indirect, but causal, as well as confounding paths are left open. We also show that the direction and magnitude of these indirect and biasing effects heavily depend on the climate in a given location. Two important conclusions can be drawn from this: 1) as in all other contexts^38^, choosing and clearly defining the estimand is crucial, and the appropriate model specification and interpretation heavily depend on this definition. It is of particular importance in this context because, 2) the total effect of a weather variable is not generalizable across different climate patterns.

### Challenges and Opportunities for Distinguishability

While we can anticipate and explain the biases arising in different scenarios with our knowledge of the causal variables and their structure, often the question to be answered is not just how large the effects of a known set of causal variables are, but which variables matter in the first place. Influenza is an example of this, with much of the debate focusing on the relative importance of RH and Te compared to absolute measures of humidity^8,10–14^. Tools approximating the out-of-sample predictive ability of a model, such as the AIC, are often used to compare competing hypothetical model structures^39^; however, in fitting scenario Td/Te-RH, we showed that relying on the AIC alone can lead to the selection of the wrong model structure. While the approximated predictive power of this wrong model is comparable to that of the true model, a mechanistic interpretation of its estimates would be misleading. Echoing previous simulation studies^40^, we therefore emphasize that some causal structures can lead to non-causal models rivaling or outperforming the causal model in measures of predictive performance, thereby limiting their use as a causal inference tool in these contexts. In the particular example of Te, RH, and Td, the “failure” of the AIC is the result of what is essentially an identifiability problem: Since any of the three variables can be approximated by the other two, multiple parameter sets can lead to very similar trajectories. This is the case not just for observational data but also experimental studies: Since RH is an almost deterministic function of Te and Td, an intervention on RH holding Te constant is an intervention on Td. Hence, if Te is accounted for, it is not possible to attribute an effect to RH rather than Td. In our example, we also demonstrated how the linear approximation breaks down in certain (relatively dry) conditions^23^. This could be a promising avenue to disentangle effects by strategically choosing locations where this relationship no longer holds or creating these conditions experimentally. However, we also show that even when the linear approximation does not hold exactly, e.g., in Las Vegas or for SH instead of Td, distinguishing between model versions becomes difficult with higher levels of process noise (see supplementary section 2.2).

### Scope and Limitations

Our model and simulation framework is simplified. We do not, for example, include more intricate and complex aspects of transmission, such as contact patterns or viral evolution. We also assume a direct effect of outdoor weather conditions on transmission, although indoor conditions and indirect effects, e.g., via mixing behavior likely have an impact on transmission in a real-world setting^41,42^. However, while these complexities may be important to account for when working with real-world data, doing so would not prevent the biasing structures we describe here.

Further, we only include three weather variables in this study. While others, such as UV radiation and precipitation have been hypothesized to play a role in the transmission of respiratory pathogens^14,43^, the three variables discussed here are representative of the main variables to have been suggested as causal drivers of influenza transmission^10,12,43^ and were chosen to illustrate the wider challenges that come with highly interrelated weather variables.

### Implications for Climate Change

Estimating the effect of weather on transmission is an important building block for predicting and preventing disease burden in the face of climate change^3^. The challenges for estimation we outline here therefore hold implications for further research regarding the impact of climate change on disease transmission. Firstly, we describe that estimates for the total effect of weather variables are specific to the climate in which they were estimated. Hence, if climate patterns change with time, earlier estimates of the total effect may become inaccurate even within the same geographical location. Secondly, we showed that the true causal model structure is not always necessary for good predictive accuracy, but this is only true if the relationships between weather variables hold. Since these relationships are largely governed by laws of physics or embedded in the definition of the variable itself, they can be expected to stay consistent overall. However, less fundamental relationships, such as the linear approximation of RH with Td and Te, should be expected to break down under certain conditions. In a location where RH drops below the 50% threshold, non-causal models that previously performed well may, for example, lose predictive accuracy. Of particular note in this context is that RH over land has been decreasing and is projected to decrease further^44,45^.

In brief, estimating the effect of weather on disease transmission is complicated by the causal structure of weather. Our work demonstrates how this structure can bias estimates as well as how knowledge of it can be helpful in anticipating biases. In particular, we highlight the importance of defining an estimand and draw attention to distinguishability issues that may limit our ability to determine the environmental drivers of transmission in certain contexts.

## Data Availability

All data and code will be available upon peer-reviewed publication.

## Acknowledgements

This work was funded by the Max Planck Society. The authors gratefully acknowledge the members of the Domenech Lab at the Max Planck Institute for Infection Biology for a constructive group discussion of the manuscript. We thank Prof. Dr. Stephan Pfahl for a helpful discussion of the relationships between weather variables, during the early stages of this project.

