## Supplementary Materials for "Causal relationships between weather variables can hinder model-based inference of their effects on disease transmission"

#### 1 Supplementary Methods

##### 1.1 Transmission Model

For the transmission model used for both simulation and estimation, we divided the infectious and exposed compartments into two compartments each, in order to achieve a more realistic distribution of the time spent in these compartments[1]. The model has a fixed, daily time step ($\Delta t = 1$) and is defined by the following difference equations:

$$S_{t+1} = S_t + \mu N + \alpha R_t - (\lambda_t + \mu) S_t$$

$$E_{1,t+1} = E_{1,t} + \lambda_t S_t - (2\sigma + \mu) E_{1,t}$$

$$E_{2,t+1} = E_{2,t} + 2\sigma \left( E_{1,t} - E_{2,t} \right) - \mu E_{2,t}$$

$$I_{1,t+1} = I_{1,t} + 2\sigma E_{2,t} - (2\gamma + \mu) I_{1,t}$$

$$I_{2,t+1} = I_{2,t} + 2\gamma \left( I_{1,t} - I_{2,t} \right) - \mu I_{2,t}$$

$$R_{t+1} = R_t + 2\gamma I_{2,t} - (\mu + \alpha) R_t$$

Where

$$\lambda_t = \beta_t \frac{I_{1,t} + I_{2,t}}{N}$$

is the force of infection, $\beta_t$ is the transmission rate, N is the total population size and is assumed to be constant, $\mu$ is the birth and death rate, $\sigma$ is the transition rate from the exposed to the infected compartments, $\gamma$ is the recovery rate, and $\alpha$ is the rate of waning immunity. The mean transmission rate $\bar{\beta}$ is given by:

$$\bar{\beta} = \frac{R_0 (2\gamma + \mu)^2 (\mu + 2\sigma)^2}{4(4\gamma + \mu)\sigma^2}$$

where $R_0$ is the basic reproduction number. For simulations only, we added process noise by multiplying the transmission rate by a value $dW$ drawn from a gamma distribution with mean = 1 and a standard deviation $\sigma_\beta$ at each time step. We chose to keep the intensity of the process noise very low [2,3], in order to be able to attribute arising biases to the causal structure of weather variables rather than have process noise be a potential major source of error.

The magnitudes for the effect of weather variables were crudely calibrated to achieve an inter-seasonal variation of ~15% in the transmission rate for Tel Aviv, as previously observed based on influenza data reported by Yaari et al[4]. This was done separately for sensitivity analyses with different functional forms and for the sensitivity analysis using specific humidity data. For calibration purposes only, we therefore also extracted weather data for Tel Aviv (*Csa*, subtropical Mediterranean climate). The realized variation in the weather-forced multiplier to the transmission rate (i.e., the part of the transmission rate that is modulated by weather variables) is visualized in Figure S11.

Simulations were initialized at the seasonally unforced equilibrium and run for 210 years. Seasonal forcing for the first 200 years of these simulations was achieved by fitting sine waves to each of the three weather variables and replacing the real weather variables with these sine waves before introducing the real weather data for the last 10 years of the simulations. Only the last 10 years of data, based on real weather observations, were retained for analysis.

##### 1.1.1 School Holiday Proxy

The period of reduced transmission emulating a school holiday effect was set from roughly mid-June to mid-August for all locations and years. To maintain a seasonal mean of 1, we included a normalizing correction term $\kappa = 1 - \delta_{\text{Hol}}(1 - 2p_{\text{school}})$ , where $p_{school} = \frac{44}{52}$ is the proportion of the year without reduced transmission.

We compute the multiplier ($H_t$ ) for the transmission rate as follows:

$$\mathrm{H}_t = \frac{\left(1 + \delta_{\mathrm{Hol}} \times \mathrm{holiday}_t\right)}{\kappa}$$

Where the variable $holiday_t$ takes the value –1 during the above-defined holiday period and 1 outside of it. During the holiday period, we specified a 40% reduction in transmission[5] ($\delta_{Hol} = 0.25$).

##### 1.1.2 Observation Model

In order to simulate the noise and underreporting typically found in case-count data, we specified an observation model in addition to the process model described above. The true case-count, based on the process model alone, is given by

$$CC_{t+1} = 2\gamma I_{1,t}$$

We sampled this true rate using a negative binomial distribution, with a mean reporting rate $\bar{\rho}$ and overdispersion parameter $\rho_k$ to give the observed case-count $CC_t^{Obs}$ :

$$CC_t^{Obs} \sim NB(\mu_t = \bar{\rho}CC_t, \rho_k)$$

We note that the value of $\rho_k$ (0.04, Table S1) used for simulation is well below equivalent estimates from observational studies[6]. As for the process noise, we made this choice in order to focus on the challenges arising from the causal structure rather than the previously documented issues caused by measurement noise[6,7].

#### 1.2 Parameter estimation

Before estimation, all parameters were transformed to an unconstrained scale. Parameters for the effect of weather were restricted to values between -2 and 2 using a scaled logit transformation. Similarly, estimates for R0 were restricted to be between 1 and 20. The mean reporting probability $\bar{\rho}$ was logit-transformed, while the overdispersion parameter $\rho_k$ was log-transformed. Fitting was initialized at the true simulated states at day 0.

For each simulated dataset and assumed scenario, the optimization was run five times with a different set of starting parameters and only results from the run with the highest maximum log-likelihood were retained. Convergence was assessed using multiple diagnostics, including optimizer convergence criteria, successful computation of Hessian-based standard errors, model fit, and the consistency of estimates across stochastic replicates. Collectively, these measures suggest convergence was achieved across all models and scenarios.

#### 1.3 Sensitivity analysis: functional forms for the effect of weather

To assess whether any of our results depend on the exponential functional form by which weather variables modulate the transmission rate in our model, we tested two additional functional forms: a truncated linear and a scaled logistic form. For these, the total transmission rate was calculated as follows:

Linear:

$$\beta_t = \bar{\beta} \times \max\left(0,\ 1 + \delta_{Te}\frac{Te}{10} + \delta_{RH}\frac{RH}{10} + \delta_{Td}\frac{Td}{10}\right) \times \mathrm{H}_t \times dW_t$$

Logistic:

$$\beta_t = \bar{\beta} \times \left(\frac{2}{1 + \exp\left(\delta_{Te}\frac{Te}{10}\right)} \times \frac{2}{1 + \exp\left(\delta_{RH}\frac{RH}{10}\right)} \times \frac{2}{1 + \exp\left(\delta_{Td}\frac{Td}{10}\right)}\right) \times \mathrm{H}_t \times dW_t$$

where Te, RH, and Td are each centred on their location-specific mean. For the logistic version, the magnitude of the meteorological parameters was adjusted to achieve a level of inter-seasonal variation in the transmission rate equivalent to that in the exponential and linear versions (scenario Te-RH: $\delta_{Te} = 0.12$, $\delta_{Td} = 0$, $\delta_{RH} = 0.12$ ), scenario Td: $\delta_{Te} = 0$, $\delta_{Td} = 0.26$, $\delta_{RH} = 0$,). Importantly, while the parameter values are positive, they result in a negative effect of the weather variables.

#### 1.4 Numerical implementation

All simulations and analyses were done in R 4.4.2. For both simulation and estimation, the transmission model was implemented in the R package {pomp} (version 6.3)[8]. The subplex algorithm used for trajectory matching was implemented using {nloptr}’s (version 2.2.1)[9] “Sbplx”.

#### 1.5 Implied $\hat{\delta}_{\mathrm{Te}}$ and $\hat{\delta}_{RH}$ based on the linear approximation

In humid conditions, Td can be linearly approximated based on Te (in °C) and RH (in %) using equation 1 in the main text[10], which can be rewritten as

$$Td \approx Te + \frac{\mathrm{RH}}{5} - 20$$

Since centering the variables renders the constant obsolete, dividing all weather variables by 10 and centering them on their mean (denoted by the asterisk), as was done for the simulation and estimation, gives

$$\frac{Td^*}{10} = \frac{Te^*}{10} + \frac{1}{5} \frac{\mathrm{RH}^*}{10}$$

Multiplying this rule by $\delta_{Td}$ then gives

$$\delta_{Td} \frac{Td^*}{10} = \delta_{Td} \frac{Te^*}{10} + \frac{\delta_{Td}}{5} \frac{\mathrm{RH}^*}{10}$$

For $\delta_{Td} = -0.13$ the implied coefficients in (Te, RH) coordinates are therefore

$$\hat{\delta}_{Te} = \delta_{Td} = -0.13, \qquad \hat{\delta}_{\mathrm{RH}} = \frac{\delta_{Td}}{5} = -0.026$$

### 2 Supplementary Discussion

#### 2.1 Functional Forms

Our sensitivity analysis to assess the dependence of our results on the chosen functional form found very little difference in results between the three assessed functional forms. This is likely because when the associated coefficients are small (as is the case here), non-linear forms such as exponential or logistic functions become near-linear. Future work should assess how this may differ for non-monotonic functional forms, as has been suggested for the effect of humidity[11,12].

#### 2.2 The AIC, Noise, and Model Misspecification

In our workflow, the intensity of process noise is essentially the level of model misspecification for the matching “control” models, since unlike observation noise, process noise is not accounted for in the estimation model. We intentionally included this mismatch to account for the fact that a perfect match of estimation model to the data-generating process is impossible in reality. However, since we include minimal process noise in our main analysis, the extent of model misspecification we include here is unrealistically low[2,3]. Even at these extremely low levels of model misspecification, the AIC cannot distinguish between the deterministic version of the data-generating model (Td) and the Te-RH model version in humid locations. While the AIC is known to penalize larger models less[13] than other, more conservative, information criteria, the fact that the correct model is identifiable in Las Vegas suggests that the results we see are not simply the product of the AIC being too liberal but instead are driven by the close relationship between the weather variables. Our sensitivity analysis with more intense (albeit still low[2,3] amount of) process noise, shows that the same problem can arise even when there is no accurate linear approximation (Las Vegas, SH instead of Td), as soon as the “correct” model is slightly more misspecified.

### 3 Supplementary Figures

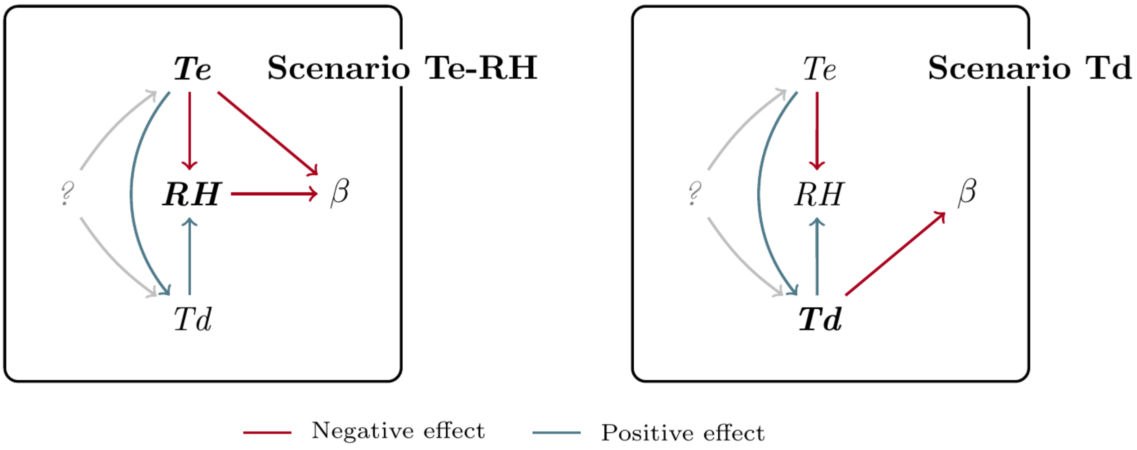


**Figure S1.** Schematic illustrating the proposed causal links between weather variables, where Te represents temperature, RH relative humidity, and Td dew point temperature. The transmission rate is represented by β. The question mark represents the potential atmospheric processes affecting both Te and Td.

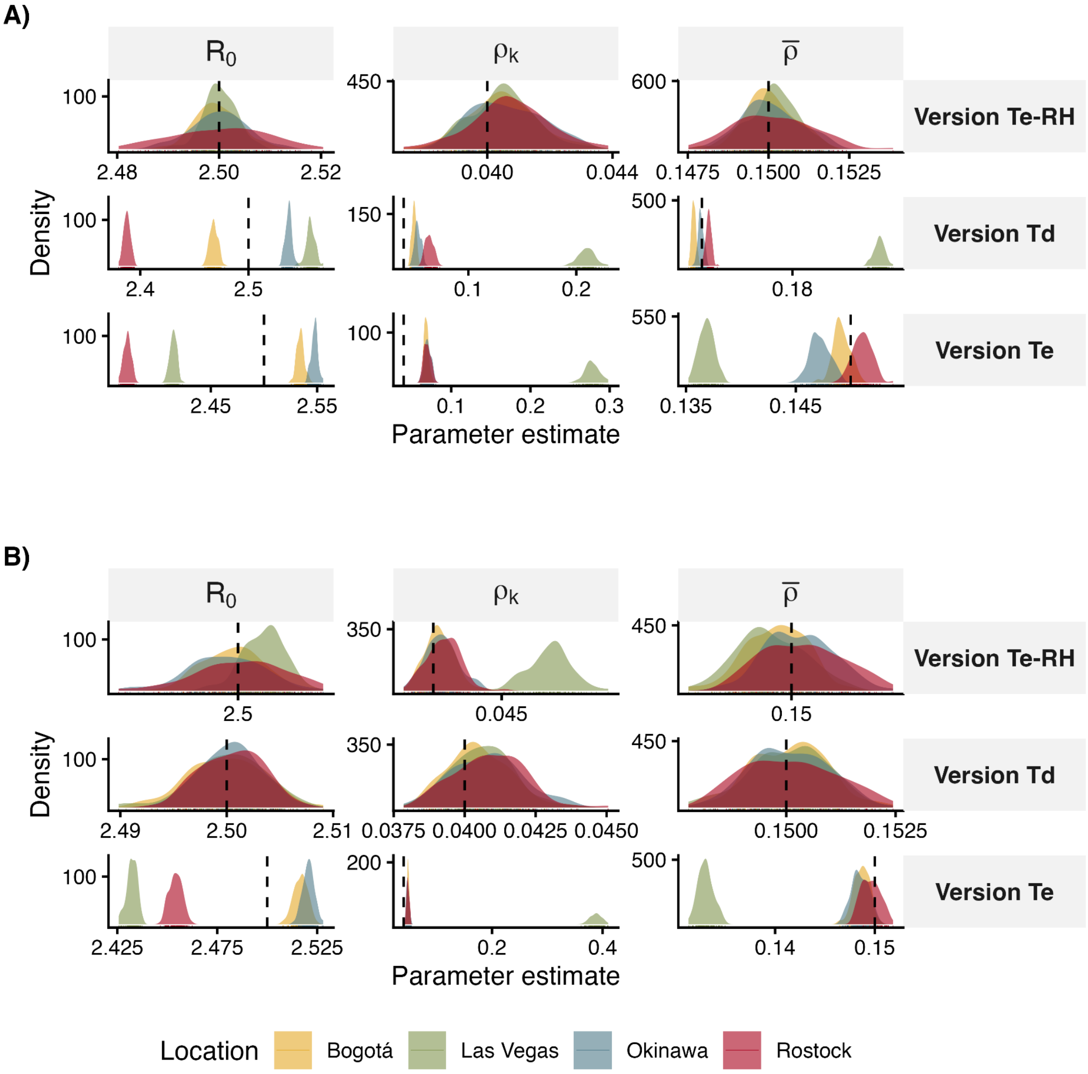



**Figure S2.** Density plot (across stochastic replicates) of Maximum Likelihood Estimates for the value of non-weather parameters. Horizontal facets correspond to the different estimation model versions. A) Simulation scenario Te-RH. B) Simulation Scenario Td. Abbreviations/Acronyms: Temperature (Te), Relative Humidity (RH), Dew Point Temperature (Td).

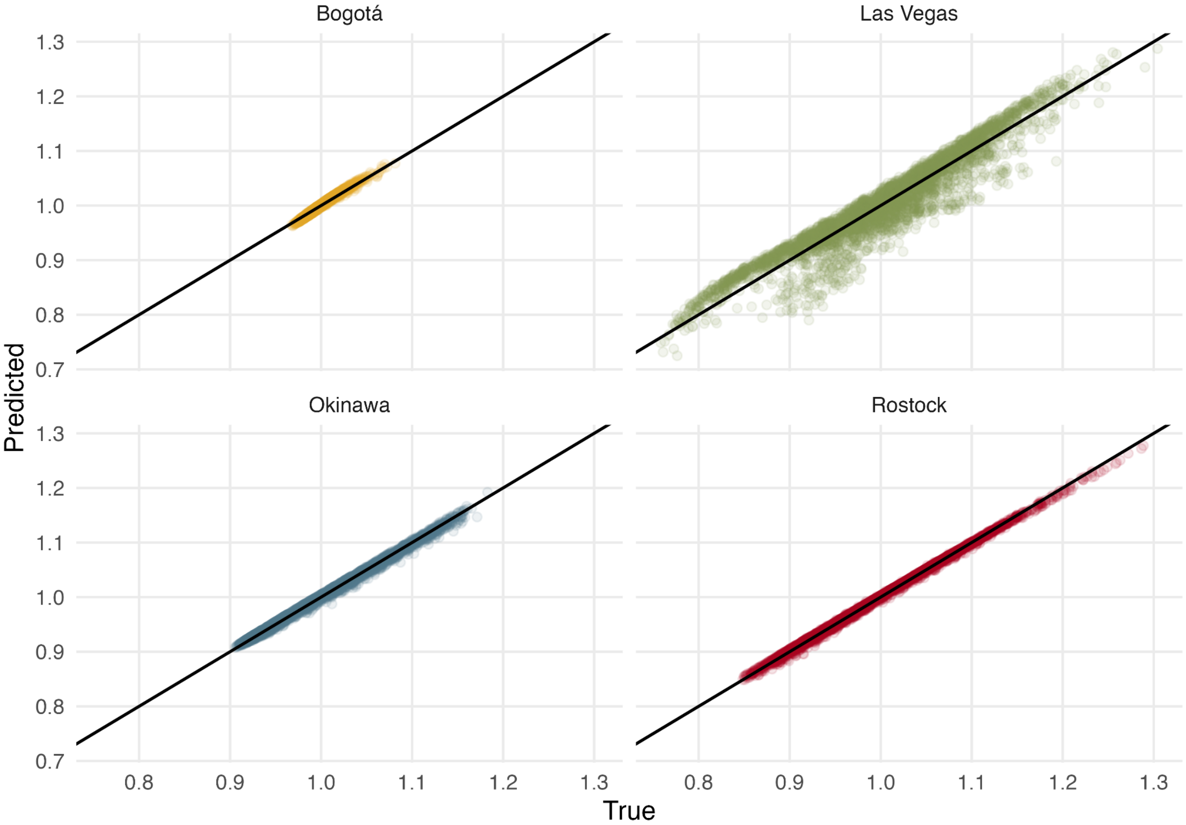


**Figure S3.** Scatter plot comparing the weather-forced component of the transmission rate underlying scenario Td simulations to the predicted weather-forced component based on estimates from estimation model version Te-RH. Results from a single stochastic replicate (rep. 50) are illustrated here as an example. Abbreviations/Acronyms: Temperature (Te), Relative Humidity (RH), Dew Point Temperature (Td).

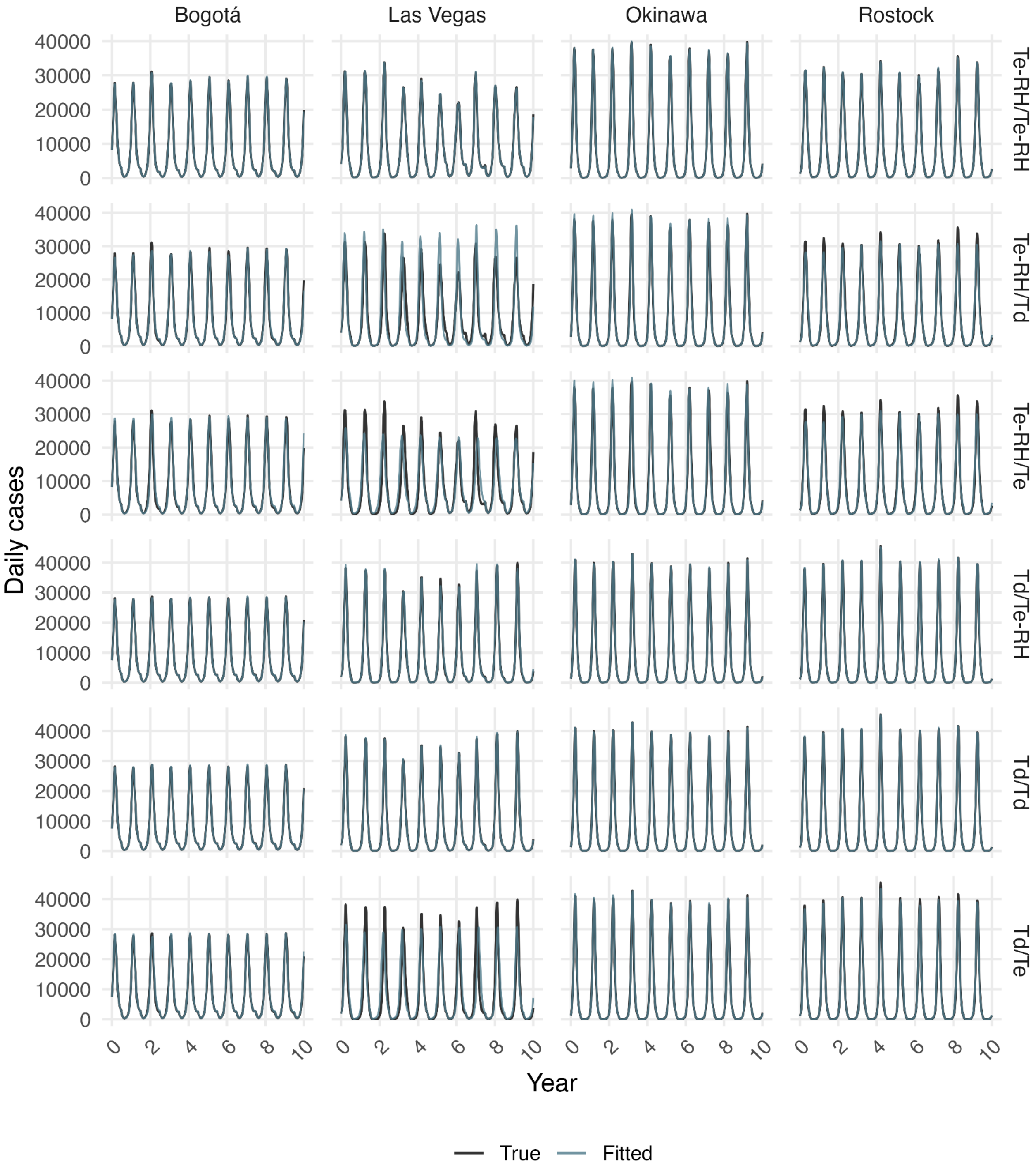


**Figure S4.** Model predictions for each fitting scenario plotted against the ground truth. Results from a single stochastic replicate (rep. 1) are illustrated here as an example. Abbreviations/Acronyms: Temperature (Te), Relative Humidity (RH), Dew Point Temperature (Td).

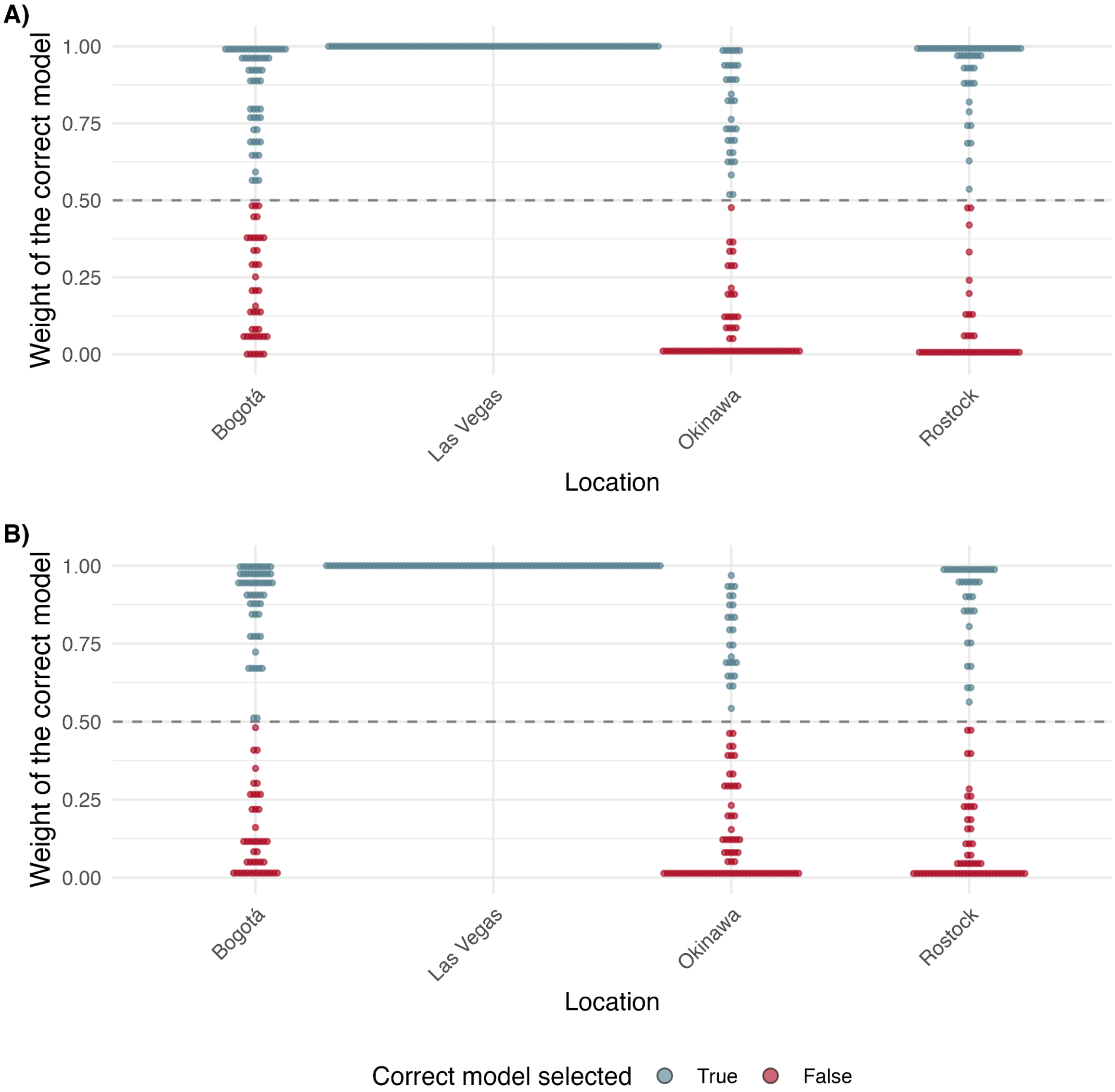



**Figure S5.** Results from sensitivity analyses varying the functional form of the weather effect. Akaike weights for the “correct” estimation model (Td) compared to the other estimation model versions (Te, Te-RH) by location. Each dot represents the weight calculated for a single replicate of simulation scenario Td. Although all three model versions were compared for each replicate, only two versions (Td and Te-RH) were ever assigned any weight, hence, a weight of 0.5 was chosen as the cut-off for model selection. A) logistic functional form B) linear functional form. Abbreviations/Acronyms: Temperature (Te), Relative Humidity (RH), Dew Point Temperature (Td).

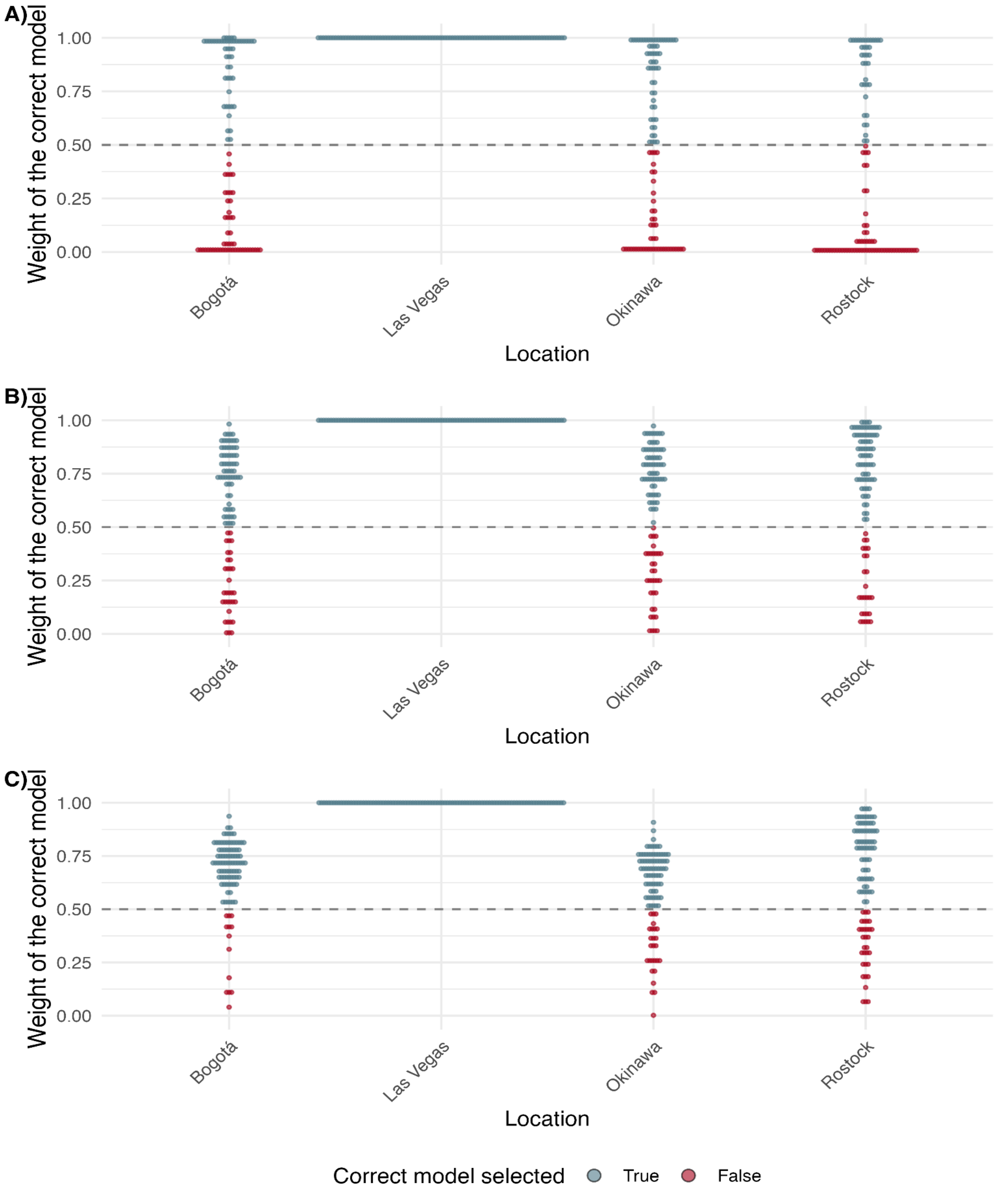


**Figure S6.** Results from sensitivity analyses varying the value of the $R_0$ parameter. Akaike weights for the “correct” estimation model (Td) compared to the other estimation model versions (Te, Te-RH) by location. Each dot represents the weight calculated for a single replicate of simulation scenario Td. Although all three model versions were compared for each replicate, only two versions (Td and Te-RH) were ever assigned any weight, hence, a weight of 0.5 was chosen as the cut-off for model selection. A) $R_0 = 1.2$ B) $R_0 = 5$ C) $R_0 = 10$. Abbreviations/Acronyms: Temperature (Te), Relative Humidity (RH), Dew Point Temperature (Td).

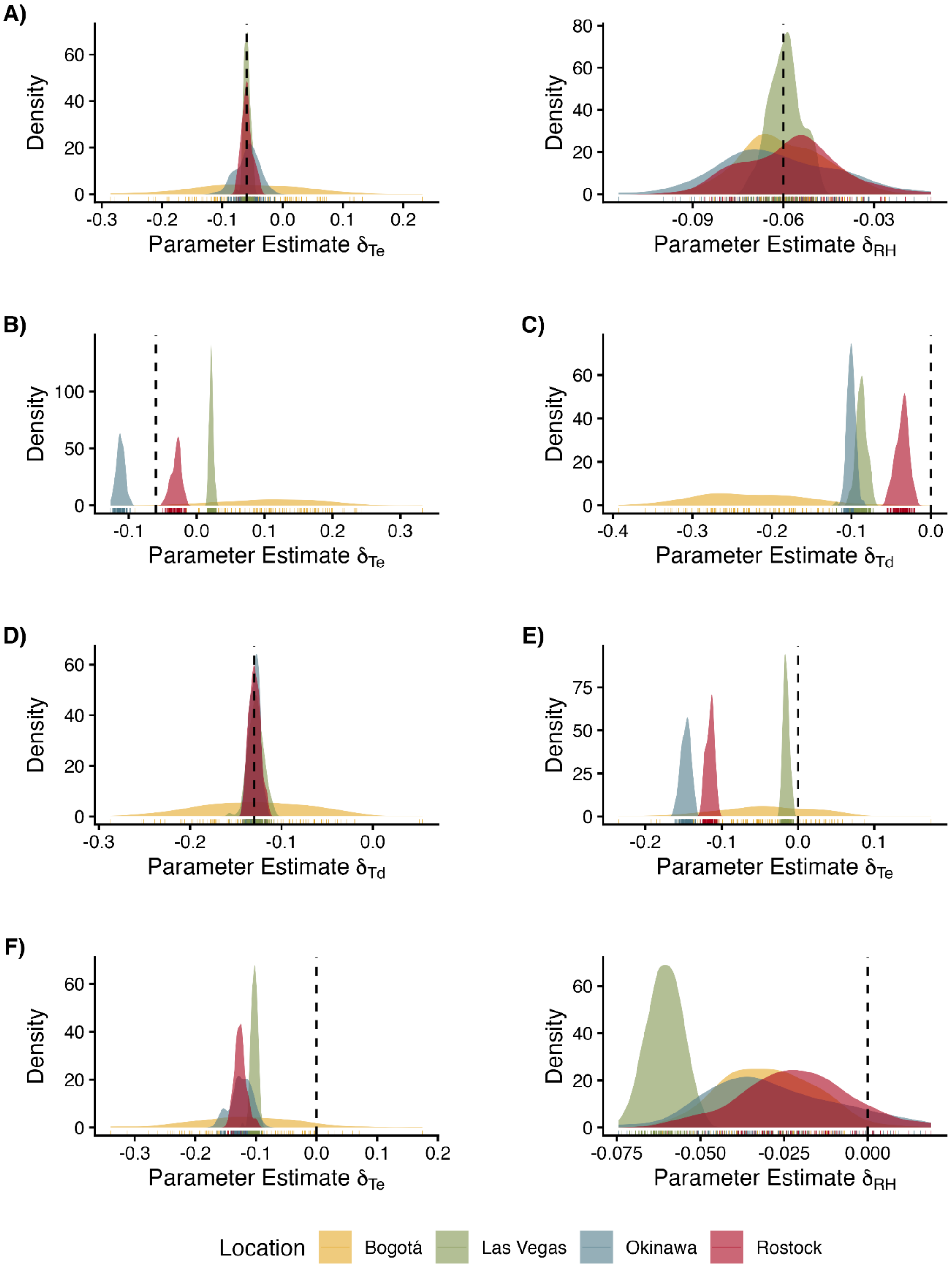


Figure S7. Estimates from the sensitivity analysis with increased process noise. Density plot (across stochastic replicates) of Maximum Likelihood Estimates for the effect of weather. The true parameter value is indicated by the dashed line. Abbreviations/Acronyms: Temperature (Te), Relative Humidity (RH), Dew Point Temperature (Td).

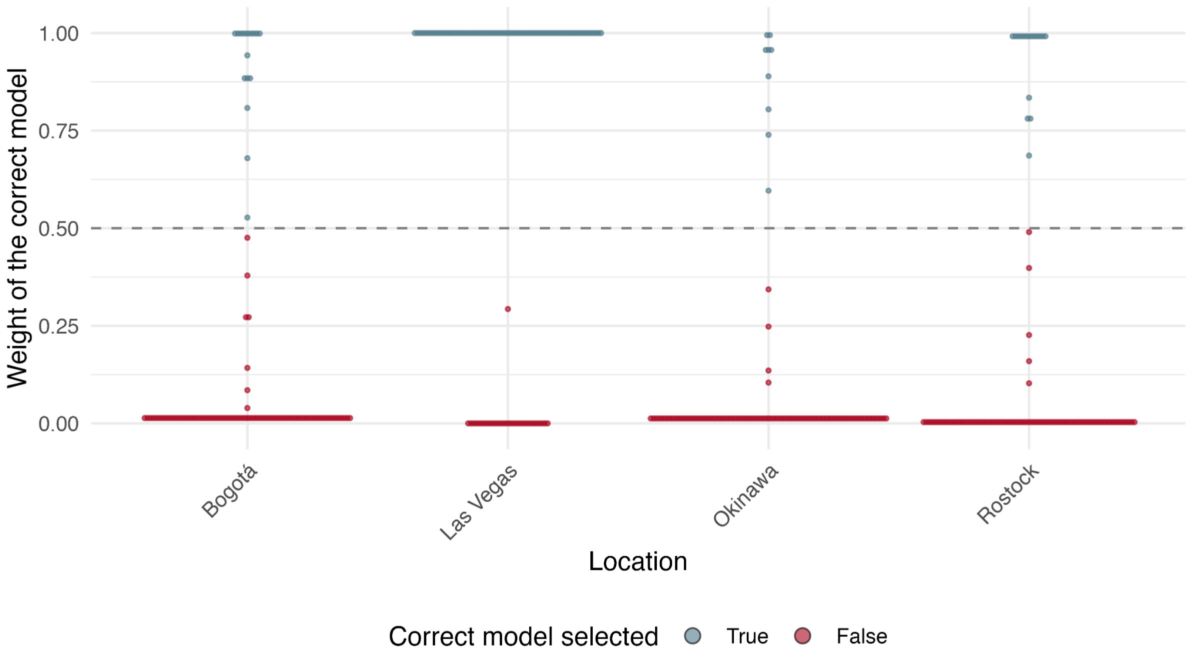


**Figure S8.** Results from the sensitivity analysis increasing process noise. Akaike weights for the “correct” estimation model (Td) compared to the other estimation model versions (Te, Te-RH) by location. Each dot represents the weight calculated for a single replicate of simulation scenario Td. Although all three model versions were compared for each replicate, only two versions (Td and Te-RH) were ever assigned any weight, hence, a weight of 0.5 was chosen as the cut-off for model selection. Abbreviations/Acronyms: Temperature (Te), Relative Humidity (RH), Dew Point Temperature (Td).

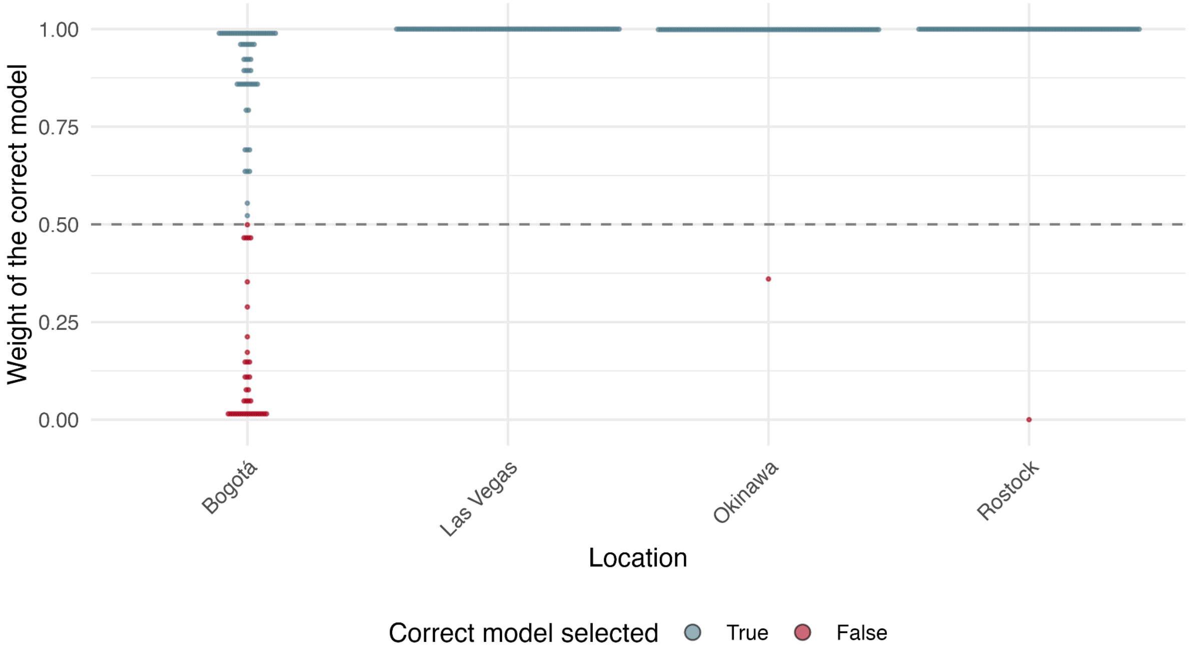


**Figure S9.** Results from the sensitivity analysis replacing Td with SH in simulation and estimation. Akaike weights for the “correct” estimation model (SH) compared to the other estimation model versions (Te, Te-RH) by location. Each dot represents the weight calculated for a single replicate of simulation scenario SH. Although all three model versions were compared for each replicate, only two versions (SH and Te-RH) were ever assigned any weight, hence, a weight of 0.5 was chosen as the cut-off for model selection. Abbreviations/Acronyms: Specific Humidity (SH), Temperature (Te), Relative Humidity (RH), Dew Point Temperature (Td).

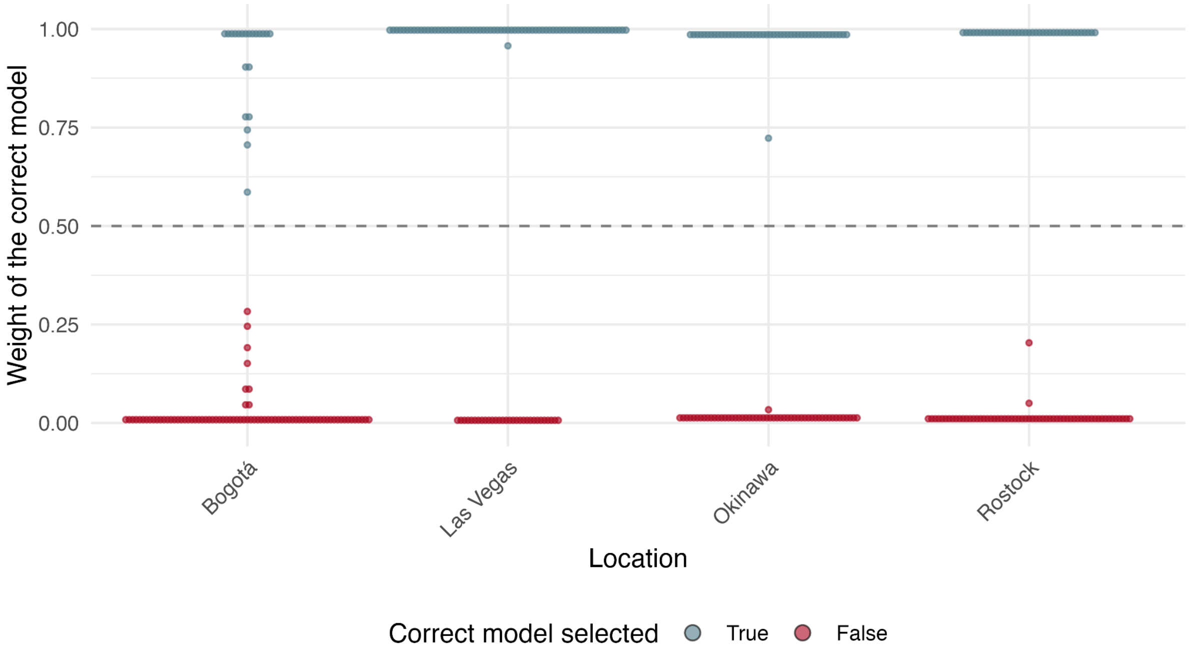


**Figure S10.** Results from the sensitivity analysis replacing Td with SH in simulation and estimation *in addition to* increasing process noise. Akaike weights for the “correct” estimation model (SH) compared to the other estimation model versions (Te, Te-RH) by location. Each dot represents the weight calculated for a single replicate of simulation scenario SH. Although all three model versions were compared for each replicate, only two versions (SH and Te-RH) were ever assigned any weight, hence, a weight of 0.5 was chosen as the cut-off for model selection. Abbreviations/Acronyms: Specific Humidity (SH), Temperature (Te), Relative Humidity (RH), Dew Point Temperature (Td).

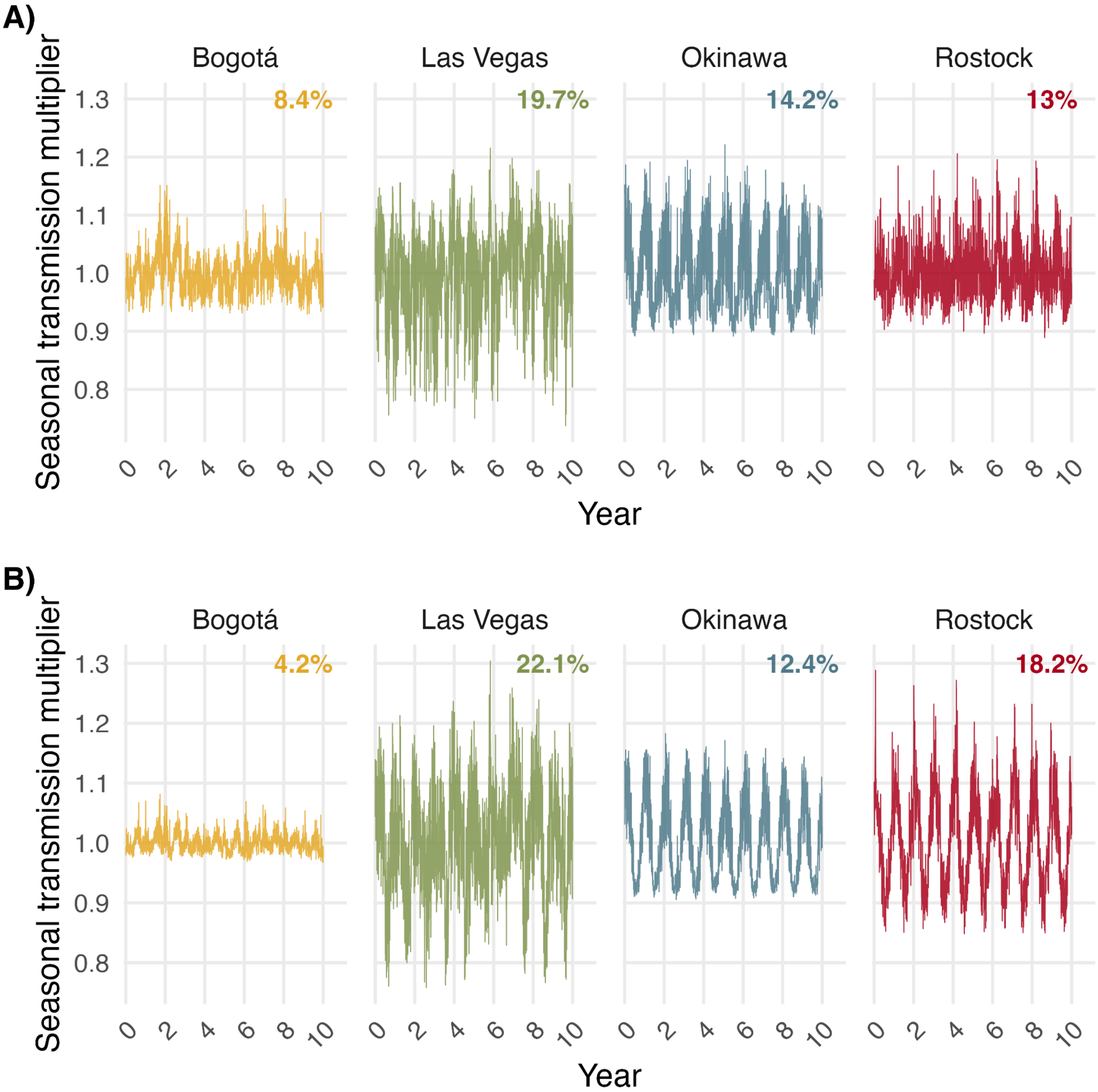


**Figure S11.** Time series of the realized weather-forced component of the transmission rate by scenario and location. The relative amplitude of annual oscillations is included in the top right corner of every panel. A) Scenario Te-RH B) Scenario Td. Abbreviations/Acronyms: Temperature (Te), Relative Humidity (RH), Dew Point Temperature (Td).

### 4 Supplementary Tables

| Description | Parameter | Value | Source |
| --- | --- | --- | --- |
| Birth/death rate (per year) | $\mu$ | 1/80 | — |
| Population size | $N$ | 5e6 | — |
| Process noise intensity | $\sigma_\beta$ | 0.02<br>(0.1) | — |
| Reporting overdispersion | $\rho_k$ | 0.04<br>(0.1) | — |
| Mean reporting probability | $\bar{\rho}$ | 0.15 | [14,15] |
| School holiday effect | $\delta_{Hol}$ | 0.25 | [5] |
| Duration of immunity (years) | $1/\alpha$ | 1 | [16] |
| Infectious period (days) | $1/\gamma$ | 5 | [17] |
| Latent period (days) | $1/\sigma$ | 7 | [18] |
| Basic reproduction number | $R_0$ | 2.5<br>(1.2, 5, 10) | [19–21] |
| Effect of temperature | $\delta_{Te}$ | -0.06 / 0 | — |
| Effect of dew point temperature<br>(Effect of specific humidity) | $\delta_{Td}$ | -0.13 / 0<br>(-0.23 / 0) | — |
| Effect of relative humidity | $\delta_{RH}$ | -0.06 / 0 | — |

**Table S1.** Parameter values used for generating simulated data with sources if applicable. Values in parentheses were used for sensitivity analyses. For the effect of weather variables, values used differ by simulation scenario and are separated by a forward slash.

| | | $\boldsymbol{\delta}_{\mathbf{Te}}$ | | | | $\boldsymbol{\delta}_{\mathbf{Td}}$ | | | | $\boldsymbol{\delta}_{\mathbf{RH}}$ | | | |
|---|---|---|---|---|---|---|---|---|---|---|---|---|---|
| ***Simulation Scenario*** | ***Model Version*** | **Las Vegas** | **Bogotá** | **Rostock** | **Okinawa** | **Las Vegas** | **Bogotá** | **Rostock** | **Okinawa** | **Las Vegas** | **Bogotá** | **Rostock** | **Okinawa** |
| **Te-RH** | Te - RH | 0.000 (0.0007) | −0.003 (0.0080) | 0.000 (0.0009) | 0.000 (0.0014) | — | | | | 0.000 (0.0004) | −0.001 (0.0013) | 0.000 (0.0013) | 0.000 (0.0013) |
| | Td | — | | | | −0.089 (0.0021) | −0.232 (0.0063) | −0.034 (0.0007) | −0.100 (0.0009) | — | | | |
| | Te | 0.082 (0.0008) | 0.164 (0.0088) | 0.031 (0.0006) | −0.052 (0.0012) | — | | | | — | | | |
| **Td** | Te - RH | −0.106 (0.0008) | −0.125 (0.0073) | −0.127 (0.0009) | −0.126 (0.0013) | — | | | | −0.062 (0.0005) | −0.030 (0.0012) | −0.023 (0.0012) | −0.027 (0.0013) |
| | Td | — | | | | 0.000 (0.0009) | −0.002 (0.0052) | 0.000 (0.0007) | 0.000 (0.0008) | — | | | |
| | Te | −0.016 (0.0011) | −0.047 (0.0072) | −0.115 (0.0007) | −0.147 (0.0010) | — | | | | — | | | |

**Table S2.** Sensitivity Analysis linear functional form: Mean of the difference between the true and estimated parameter value (mean standard error) for the effect of weather variables by location and scenario. Abbreviations/Acronyms: Temperature (Te), Relative Humidity (RH), Dew Point Temperature (Td).

| | | $\delta_{Te}$ | | | | $\delta_{Td}$ | | | | $\delta_{RH}$ | | | |
|---|---|---|---|---|---|---|---|---|---|---|---|---|---|
| ***Simulation Scenario*** | ***Model Version*** | **Las Vegas** | **Bogotá** | **Rostock** | **Okinawa** | **Las Vegas** | **Bogotá** | **Rostock** | **Okinawa** | **Las Vegas** | **Bogotá** | **Rostock** | **Okinawa** |
| **Te-RH** | Te - RH | 0.000 (0.0014) | 0.005 (0.0152) | 0.000 (0.0017) | −0.001 (0.0029) | — | | | | 0.000 (0.0008) | 0.001 (0.0027) | 0.000 (0.0026) | 0.000 (0.0027) |
| | Td | — | | | | 0.178 (0.0042) | 0.463 (0.0125) | 0.074 (0.0014) | 0.202 (0.0018) | — | | | |
| | Te | −0.166 (0.0017) | −0.321 (0.0176) | −0.058 (0.0013) | 0.106 (0.0023) | — | | | | — | | | |
| **Td** | Te - RH | 0.203 (0.0016) | 0.243 (0.0142) | 0.250 (0.0016) | 0.251 (0.0027) | — | | | | 0.117 (0.0009) | 0.061 (0.0025) | 0.043 (0.0022) | 0.054 (0.0025) |
| | Td | — | | | | 0.000 (0.0018) | 0.004 (0.0105) | −0.001 (0.0015) | 0.000 (0.0017) | — | | | |
| | Te | 0.032 (0.0022) | 0.093 (0.0143) | 0.231 (0.0014) | 0.294 (0.0021) | — | | | | — | | | |

**Table S3.** Sensitivity Analysis logistic functional form: Mean of the difference between the true and estimated parameter value (mean standard error) for the effect of weather variables by location and scenario. N.B.: For the logistic functional form, a positive parameter value corresponds to a negative effect of the weather variable, a positive bias in the estimation of this parameter is therefore equivalent to a negative bias in the other functional forms and vice versa. Abbreviations/Acronyms: Temperature (Te), Relative Humidity (RH), Dew Point Temperature (Td).

| | | **$\delta_{Te}$** | | | | **$\delta_{Td}$** | | | | **$\delta_{RH}$** | | | |
|---|---|---|---|---|---|---|---|---|---|---|---|---|---|
| ***Simulation Scenario*** | ***Model Version*** | **Las Vegas** | **Bogotá** | **Rostock** | **Okinawa** | **Las Vegas** | **Bogotá** | **Rostock** | **Okinawa** | **Las Vegas** | **Bogotá** | **Rostock** | **Okinawa** |
| **Te-RH** | Te - RH | 0.000 (0.0006) | −0.005 (0.0073) | 0.000 (0.0011) | 0.000 (0.0017) | — | | | | 0.000 (0.0003) | −0.001 (0.0013) | 0.000 (0.0010) | 0.000 (0.0015) |
| | Td | — | | | | −0.122 (0.0012) | −0.377 (0.0070) | −0.027 (0.0014) | −0.097 (0.0012) | — | | | |
| | Te | 0.063 (0.0019) | 0.290 (0.0036) | 0.046 (0.0012) | −0.042 (0.0015) | — | | | | — | | | |
| **Td** | Te - RH | −0.095 (0.0008) | −0.120 (0.0075) | −0.129 (0.0011) | −0.127 (0.0018) | — | | | | −0.047 (0.0003) | −0.029 (0.0013) | −0.025 (0.0010) | −0.027 (0.0016) |
| | Td | — | | | | 0.000 (0.0007) | −0.004 (0.0063) | 0.000 (0.0010) | 0.000 (0.0012) | — | | | |
| | Te | −0.048 (0.0016) | −0.003 (0.0045) | −0.111 (0.0009) | −0.146 (0.0013) | — | | | | — | | | |

**Table S4.** Sensitivity Analysis $R_0=1.2$: Mean of the difference between the true and estimated parameter value (mean standard error) for the effect of weather variables by location and scenario. Abbreviations/Acronyms: Temperature (Te), Relative Humidity (RH), Dew Point Temperature (Td).

| | | $\boldsymbol{\delta}_{\mathbf{Te}}$ | | | | $\boldsymbol{\delta}_{\mathbf{Td}}$ | | | | $\boldsymbol{\delta}_{\mathbf{RH}}$ | | | |
|---|---|---|---|---|---|---|---|---|---|---|---|---|---|
| ***Simulation Scenario*** | ***Model Version*** | **Las Vegas** | **Bogotá** | **Rostock** | **Okinawa** | **Las Vegas** | **Bogotá** | **Rostock** | **Okinawa** | **Las Vegas** | **Bogotá** | **Rostock** | **Okinawa** |
| **Te-RH** | Te - RH | 0.000<br>(0.0022) | −0.003<br>(0.0174) | 0.000<br>(0.0027) | 0.000<br>(0.0032) | — | | | | 0.000<br>(0.0008) | 0.000<br>(0.0015) | 0.000<br>(0.0018) | 0.000<br>(0.0023) |
| | Td | — | | | | −0.102<br>(0.0015) | −0.265<br>(0.0066) | −0.074<br>(0.0030) | −0.077<br>(0.0036) | — | | | |
| | Te | 0.024<br>(0.0038) | 0.177<br>(0.0204) | 0.010<br>(0.0032) | 0.003<br>(0.0040) | — | | | | — | | | |
| **Td** | Te - RH | −0.094<br>(0.0024) | −0.118<br>(0.0181) | −0.126<br>(0.0025) | −0.128<br>(0.0034) | — | | | | −0.069<br>(0.0009) | −0.029<br>(0.0015) | −0.025<br>(0.0018) | −0.026<br>(0.0024) |
| | Td | — | | | | 0.000<br>(0.0013) | 0.000<br>(0.0066) | 0.000<br>(0.0025) | 0.001<br>(0.0033) | — | | | |
| | Te | −0.060<br>(0.0041) | −0.017<br>(0.0184) | −0.124<br>(0.0025) | −0.125<br>(0.0036) | — | | | | — | | | |

**Table S5.** Sensitivity Analysis $R_0 = 5$: Mean of the difference between the true and estimated parameter value (mean standard error) for the effect of weather variables by location and scenario. Abbreviations/Acronyms: Temperature (Te), Relative Humidity (RH), Dew Point Temperature (Td).

| | | $\delta_{Te}$ | | | | $\delta_{Td}$ | | | | $\delta_{RH}$ | | | |
|---|---|---|---|---|---|---|---|---|---|---|---|---|---|
| ***Simulation Scenario*** | ***Model Version*** | **Las Vegas** | **Bogotá** | **Rostock** | **Okinawa** | **Las Vegas** | **Bogotá** | **Rostock** | **Okinawa** | **Las Vegas** | **Bogotá** | **Rostock** | **Okinawa** |
| **Te-RH** | Te - RH | 0.000 (0.0027) | −0.004 (0.0344) | 0.001 (0.0047) | 0.001 (0.0054) | — | | | | 0.000 (0.0019) | −0.001 (0.0042) | 0.001 (0.0042) | 0.000 (0.0035) |
| | Td | — | | | | −0.074 (0.0028) | −0.285 (0.0185) | −0.035 (0.0045) | −0.083 (0.0054) | — | | | |
| | Te | 0.042 (0.0027) | 0.284 (0.0283) | 0.041 (0.0041) | −0.003 (0.0057) | — | | | | — | | | |
| **Td** | Te - RH | −0.120 (0.0028) | −0.123 (0.0344) | −0.129 (0.0043) | −0.127 (0.0053) | — | | | | −0.062 (0.0018) | −0.030 (0.0043) | −0.025 (0.0041) | −0.026 (0.0036) |
| | Td | — | | | | 0.000 (0.0026) | −0.005 (0.0190) | 0.000 (0.0041) | 0.001 (0.0051) | — | | | |
| | Te | −0.074 (0.0029) | 0.025 (0.0271) | −0.115 (0.0038) | −0.127 (0.0054) | — | | | | — | | | |

**Table S6.** Sensitivity Analysis $R_0 = 10$: Mean of the difference between the true and estimated parameter value (mean standard error) for the effect of weather variables by location and scenario.

| | | $\boldsymbol{\delta}_{Te}$ | | | | $\boldsymbol{\delta}_{Td}$ | | | | $\boldsymbol{\delta}_{RH}$ | | | |
|---|---|---|---|---|---|---|---|---|---|---|---|---|---|
| ***Simulation Scenario*** | ***Model Version*** | **Las Vegas** | **Bogotá** | **Rostock** | **Okinawa** | **Las Vegas** | **Bogotá** | **Rostock** | **Okinawa** | **Las Vegas** | **Bogotá** | **Rostock** | **Okinawa** |
| **Te-RH** | Te - RH | 0.000 (0.0011) | −0.003 (0.0118) | 0.000 (0.0013) | 0.001 (0.0022) | — | | | | 0.000 (0.0007) | 0.000 (0.0020) | 0.000 (0.0019) | 0.000 (0.0020) |
| | Td | — | | | | −0.090 (0.0024) | −0.231 (0.0089) | −0.035 (0.0009) | −0.100 (0.0012) | — | | | |
| | Te | 0.082 (0.0009) | 0.165 (0.0118) | 0.031 (0.0008) | −0.053 (0.0015) | — | | | | — | | | |
| **Td** | Te - RH | −0.104 (0.0011) | −0.124 (0.0111) | −0.126 (0.0012) | −0.126 (0.0020) | — | | | | −0.061 (0.0007) | −0.030 (0.0019) | −0.023 (0.0016) | −0.027 (0.0019) |
| | Td | — | | | | 0.000 (0.0013) | −0.002 (0.0079) | 0.000 (0.0011) | 0.000 (0.0012) | — | | | |
| | Te | −0.015 (0.0011) | −0.048 (0.0106) | −0.115 (0.0010) | −0.148 (0.0014) | — | | | | — | | | |

**Table S7.** Sensitivity Analysis Increased Observation Noise: $\rho_k = 0.1$. Mean of the difference between the true and estimated parameter value (mean standard error) for the effect of weather variables by location and scenario. Abbreviations/Acronyms: Temperature (Te), Relative Humidity (RH), Dew Point Temperature (Td).

| | | $\boldsymbol{\delta}_{Te}$ | | | | $\boldsymbol{\delta}_{Td}$ | | | | $\boldsymbol{\delta}_{RH}$ | | | |
|---|---|---|---|---|---|---|---|---|---|---|---|---|---|
| ***Simulation Scenario*** | ***Model Version*** | **Las Vegas** | **Bogotá** | **Rostock** | **Okinawa** | **Las Vegas** | **Bogotá** | **Rostock** | **Okinawa** | **Las Vegas** | **Bogotá** | **Rostock** | **Okinawa** |
| **Te-RH** | Te - RH | 0.001 (0.0008) | 0.004 (0.0086) | 0.001 (0.0009) | 0.002 (0.0017) | — | | | | 0.001 (0.0005) | 0.000 (0.0014) | 0.002 (0.0014) | −0.002 (0.0016) |
| | Td | — | | | | −0.087 (0.0021) | −0.227 (0.0068) | −0.036 (0.0008) | −0.100 (0.0010) | — | | | |
| | Te | 0.081 (0.0008) | 0.172 (0.0093) | 0.030 (0.0007) | −0.052 (0.0013) | — | | | | — | | | |
| **Td** | Te - RH | −0.103 (0.0009) | −0.117 (0.0080) | −0.126 (0.0010) | −0.124 (0.0016) | — | | | | −0.061 (0.0005) | −0.030 (0.0014) | −0.022 (0.0013) | −0.029 (0.0015) |
| | Td | — | | | | 0.002 (0.0011) | 0.003 (0.0057) | 0.001 (0.0009) | 0.000 (0.0010) | — | | | |
| | Te | −0.015 (0.0011) | −0.041 (0.0079) | −0.115 (0.0008) | −0.147 (0.0012) | — | | | | — | | | |

**Table S8.** Sensitivity Analysis Increased Process Noise: $\sigma_\beta = 0.1$. Mean of the difference between the true and estimated parameter value (mean standard error) for the effect of weather variables by location and scenario. Abbreviations/Acronyms: Temperature (Te), Relative Humidity (RH), Dew Point Temperature (Td).

| | | $\delta_{Te}$ | | | | $\delta_{SH}$ | | | | $\delta_{RH}$ | | | |
|---|---|---|---|---|---|---|---|---|---|---|---|---|---|
| ***Simulation Scenario*** | ***Model Version*** | **Las Vegas** | **Bogotá** | **Rostock** | **Okinawa** | **Las Vegas** | **Bogotá** | **Rostock** | **Okinawa** | **Las Vegas** | **Bogotá** | **Rostock** | **Okinawa** |
| **Te-RH** | Te - RH | 0.000 (0.0007) | −0.003 (0.0078) | 0.000 (0.0009) | 0.000 (0.0014) | — | | | | 0.000 (0.0005) | 0.000 (0.0013) | 0.000 (0.0012) | 0.000 (0.0013) |
| | Td | — | | | | −0.259 (0.0062) | −0.294 (0.0076) | −0.084 (0.0016) | −0.113 (0.0010) | — | | | |
| | Te | 0.082 (0.0008) | 0.167 (0.0087) | 0.031 (0.0006) | −0.052 (0.0012) | — | | | | — | | | |
| **Td** | Te - RH | −0.064 (0.0007) | −0.171 (0.0075) | −0.096 (0.0009) | −0.204 (0.0015) | — | | | | −0.037 (0.0004) | −0.043 (0.0013) | −0.022 (0.0013) | −0.042 (0.0014) |
| | Td | — | | | | 0.000 (0.0024) | −0.003 (0.0067) | 0.000 (0.0016) | 0.000 (0.0011) | — | | | |
| | Te | −0.013 (0.0007) | −0.059 (0.0080) | −0.085 (0.0006) | −0.233 (0.0013) | — | | | | — | | | |

**Table S9.** Sensitivity Analysis: SH as an absolute measure of humidity instead of Td in simulation and estimation. Mean of the difference between the true and estimated parameter value (mean standard error) for the effect of weather variables by location and scenario. Abbreviations/Acronyms: Temperature (Te), Relative Humidity (RH), Dew Point Temperature (Td).

| | | $\boldsymbol{\delta}_{Te}$ | | | | $\boldsymbol{\delta}_{SH}$ | | | | $\boldsymbol{\delta}_{RH}$ | | | |
|---|---|---|---|---|---|---|---|---|---|---|---|---|---|
| ***Simulation Scenario*** | ***Model Version*** | **Las Vegas** | **Bogotá** | **Rostock** | **Okinawa** | **Las Vegas** | **Bogotá** | **Rostock** | **Okinawa** | **Las Vegas** | **Bogotá** | **Rostock** | **Okinawa** |
| **Te-RH** | Te - RH | 0.001 (0.0008) | 0.004 (0.0086) | 0.001 (0.0009) | 0.002 (0.0017) | — | | | | 0.001 (0.0005) | 0.000 (0.0014) | 0.002 (0.0014) | -0.002 (0.0016) |
| | Td | — | | | | -0.254 (0.0063) | -0.288 (0.0084) | -0.086 (0.0018) | -0.113 (0.0011) | — | | | |
| | Te | 0.081 (0.0008) | 0.172 (0.0093) | 0.030 (0.0007) | -0.052 (0.0013) | — | | | | — | | | |
| **Td** | Te - RH | -0.063 (0.0008) | -0.164 (0.0083) | -0.095 (0.0010) | -0.202 (0.0017) | — | | | | -0.036 (0.0005) | -0.042 (0.0014) | -0.020 (0.0014) | -0.043 (0.0017) |
| | Td | — | | | | 0.004 (0.0027) | 0.002 (0.0074) | 0.001 (0.0019) | 0.001 (0.0013) | — | | | |
| | Te | -0.013 (0.0007) | -0.054 (0.0086) | -0.085 (0.0007) | -0.232 (0.0015) | — | | | | — | | | |

**Table S10.** Sensitivity Analysis: SH as an absolute measure of humidity instead of Td in simulation and estimation *and* additional process noise. Mean of the difference between the true and estimated parameter value (mean standard error) for the effect of weather variables by location and scenario. Abbreviations/Acronyms: Temperature (Te), Relative Humidity (RH), Dew Point Temperature (Td).
